# What did we learn from the first prospective, randomized, double-blind, placebo-controlled study of epalrestat therapy in pediatric participants with Phosphomannomutase 2 Deficiency (PMM2-CDG)?

**DOI:** 10.64898/2026.12.22.26371242

**Authors:** Lisa M. Kim, Queenie K.-G. Tan, Rory Tinker, Mustafa Sadek, Jehan Mousa, Sigalit Caron, Joel Reid, Sara Hassan, Bryce Kuschel, Brad Jorde, Tamas Kozicz, Wei Wang, Ethan Perlstein, Eva Morava

## Abstract

**Purpose:** Epalrestat, an aldose reductase inhibitor, reduced sorbitol and increased glucose-1,6-bisphosphate (G16BP) levels *in vitro*, and improved metabolic and clinical phenotypes in N-of-1 trials in phosphomannomutase 2-congenital disorder of glycosylation (PMM2-CDG).

**Methods:** We screened 42 participants, excluded 4 due to liver fibrosis by FibroScan, and conducted a randomized, double-blind, placebo-controlled trial in 38 pediatric participants with PMM2-CDG (NCT04925960). The primary endpoint combined changes in urine sorbitol, antithrombin-III (ATIII) activity, and International Cooperative Ataxia Rating Scale (ICARS).

**Results:** The primary endpoint did not differ significantly between treatment groups. Each component demonstrated important limitations: sorbitol was influenced by nonstandardized intake, ATIII lacked sensitivity, ICARS was not applicable to non-verbal autistic participants with severe intellectual disability. Serious adverse events were more frequent with epalrestat, largely attributable to one participant with advanced disease. Exploratory analyses showed liver stiffness correlated with biochemical markers of hepatic function, warranting validation in larger cohorts. Post-hoc stratification based on structural predictions of G16BP-mediated chaperone responsiveness identified a subgroup demonstrating greater ICARS improvement with epalrestat than placebo.

**Conclusions:** This first randomized, double-blind trial in PMM2-CDG guides outcome measure selection and identifies underrecognized liver fibrosis. Mechanism-based genotype stratification defined a clinically responsive subgroup, supporting precision medicine approaches for future clinical trials.

## Introduction

Phosphomannomutase 2 congenital disorder of glycosylation (PMM2-CDG; OMIM:212065) is caused by biallelic pathogenic variants in *PMM2* (HGNC:9115; reference transcript NM_000303.3), which encodes the enzyme phosphomannomutase 2 (PMM2)^1^. Deficient PMM2 activity impairs the conversion of mannose-6-phosphate to mannose-1-phosphate, reduces GDP-mannose availability, and results in defective protein N-glycosylation and multisystem disease^2^.

Epalrestat, an aldose reductase inhibitor approved for diabetic neuropathy in Asia, has emerged as a potential repurposed therapy aimed at restoring metabolic flux and improving glycosylation^3,4^. Experimental studies in patient-derived fibroblasts show that epalrestat can increase PMM2 enzymatic activity, with reported improvements ranging from approximately 30% to 400%^5^. The proposed mechanism involves inhibition of aldose reductase, which redirects glucose metabolism away from the polyol pathway toward the production of glucose 1,6-bisphosphate (G16BP), an endogenous activator that stabilizes PMM2 homodimers and enhances enzyme activity^6,7^. PMM2 deficiency is associated with increased polyol production, particularly sorbitol, due to altered glucose metabolism. Epalrestat reduces intracellular sorbitol levels in patient-derived fibroblasts and urinary sorbitol levels, decreases the overall polyol pool, and redirects metabolic flux towards sugar-nucleotide synthesis. Elevated urinary sorbitol has been identified as a biomarker associated with disease severity and neuropathy in PMM2-CDG and may serve as a pharmacodynamic marker of treatment response^5^. Epalrestat also promotes synthesis of glycosylation precursors, including mannose-1-phosphate, GDP-mannose, and G16BP, leading to partial correction of N-glycosylation defects in patient-derived fibroblasts^6^. Glycoproteomic analyses show that nearly half of the glycopeptides reduced in PMM2-deficient cells improve after treatment, suggesting partial restoration of glycoprotein glycosylation^5^.

In N-of-1 trials, improvements in glycosylation biomarkers, including carbohydrate-deficient transferrin (CDT), have also been reported^8^. Clinical observations from N-of-1 studies indicate that epalrestat treatment can rapidly reduce urinary sorbitol levels, often within three months, with stabilization of polyol metabolites during long-term therapy. Reported clinical benefits included improvements in ataxia, lower limb strength, speech, growth parameters, liver enzymes, coagulation abnormalities, and neurological severity scores (NPCRS). These effects were hypothesized to reflect both improved glycosylation and reduced sorbitol-related neurotoxicity^5^. Epalrestat has been well tolerated, with no significant adverse events reported in treated PMM2-CDG patients. However, current evidence remains limited to small cohorts and case studies, and larger controlled studies are needed to confirm efficacy and long-term safety. Based on the promising *in vitro* and preliminary data, we initiated a clinical trial to evaluate the symptomatic and metabolic response in pediatric participants with PMM2-CDG who were treated with oral epalrestat therapy. Given the potential for epalrestat-associated liver toxicity, we incorporated liver FibroScan assessment as part of the exclusion criteria for the first time in a PMM2-CDG cohort^9,10^. Here, we report a randomized, double-blind, placebo-controlled trial of epalrestat in pediatric PMM2-CDG participants, evaluating a multi-component primary endpoint of change in urine sorbitol, antithrombin III (ATIII) activity, and International Cooperative Ataxia Rating Scale (ICARS) score^11^. We additionally report post hoc analyses characterizing associations between liver FibroScan measurements and biochemical markers of hepatic function, and identifying genotype-based predictors of treatment response.

## Materials and Methods

### Clinical trial

#### Design

This was a prospective, single-center, randomized, double-blind, placebo-controlled trial designed within a superiority framework to assess the safety, tolerability, and clinical and metabolic response in pediatric participants with PMM2-CDG on oral epalrestat versus placebo (NCT04925960). Institutional Review Board (IRB) approval was obtained from Mayo Clinic (22-005542) and Icahn School of Medicine at Mount Sinai (24-01598). The study began on 10 November 2022, with recruitment over 3 months. Participants were recruited from all over the US and traveled to Mayo Clinic for eligibility assessment and follow-up visits. After signing the study-specific informed consent form, pediatric participants diagnosed with PMM2-CDG were screened for eligibility. Eligible participants were stratified for randomization in four strata based on baseline urine sorbitol level (not elevated vs. elevated [≤ 5 µmol/mmol creatinine vs. > 5 µmol/mmol creatinine]) and age (< 7 years vs. ≥ 7 years). Within each stratum, eligible participants were randomized in a 1:1 ratio to epalrestat or placebo on Day 1. Computer generated randomization schemes for the four strata were prepared by the study biostatistician. An unblinded project manager assigned treatment to the randomization codes and provided the schemes to the research pharmacy. For each participant, the pharmacist used the next consecutive unassigned row within the applicable stratum. The allocation record was maintained in a secure pharmacy file inaccessible to blinded clinical staff. Remote visits were completed at Day 30 and Day 60. Participants were to return to the clinic every 3 months through the Month 24 visit. The study was double-blind, i.e., there were no differences in study drug presentation between epalrestat and placebo. In addition, the investigator, clinical staff members, study participants, participants’ parents/guardians, and most representatives of the Clinical Research Organization (CRO) were blinded to the randomly assigned study drug, urine polyol levels determined after Screening and all PK results prior to open-label extension (OLE).

#### Eligibility criteria

Participants were aged 2 to 18 years with a diagnosis of PMM2-CDG, based on molecularly confirmed biallelic *PMM2* pathogenic variants. Exclusion criteria included hepatic impairment (AST or ALT > 5x ULN or bilirubin > 2x ULN) in the last 6 months prior to screening, synthetic liver dysfunction (serum albumin < 2.8 g/dL) at screening, or diagnosis of liver fibrosis (FibroScan > 7 kPa) at screening, renal impairment defined as serum creatinine > 0.5 mg/dL (≤ 6 years); > 0.7 mg/dL (7-10 years); > 1.24 mg/dL (≥ 11 years), low platelet count (< 125x10^9^/L) or anemia (Hgb < 10 g/dL). Participants were not allowed to use any other investigational drugs, including acetazolamide, in the past 28 days or use an investigational biologic in the past 12 months.

#### Dosage

Epalrestat was administered orally or via feeding tube at 3.0 mg/kg/day, divided into three doses. Matching placebo was administered on the same schedule.

#### Primary endpoint

The primary endpoint was the change from baseline to Month 15 in a multi-component endpoint encompassing urine sorbitol, ATIII, and the ICARS score.

#### Secondary endpoints

Secondary endpoints were evaluated at the last study visit prior to an OLE. Secondary endpoints, in hierarchical order, were: (1) Change from baseline in urine polyols (sorbitol and mannitol); (2) Change from baseline in total Nijmegen Pediatric CDG Rating Scale (NPCRS) and total ICARS scores; (3) Change from baseline in liver enzymes (ALT, AST, alkaline phosphatase [ALP]); (4) Change from baseline in transferrin ratios (transferrin mono-oligo/di-oligo ratio, transferrin A-oligo/di-oligo ratio); and (5) Change from baseline in body mass index (BMI) percentile.

#### Safety measures

Safety measures included incidence of treatment-emergent adverse events (TEAEs), clinical safety laboratory evaluations, including drug-induced liver injury (DILI) and Hy’s Law, and vital signs^12^.

#### Determination of sample size

The planned enrollment was approximately 40 participants. This enrollment was based on what is reasonable and feasible for this rare, congenital condition.

#### Statistical methods

Statistical methods included six analysis sets. 1) The *Screened* analysis set included all participants who signed the informed consent form (ICF)/for whom the ICF was signed. 2) The *Safety* analysis set consisted of all participants who received any amount of study drug. Treatment assignment was based on the treatment actually received. 3) The *Intent-to-Treat (ITT)* analysis set (secondary efficacy analysis set) consisted of all randomized participants who received any amount of study drug. Treatment assignment was based on the randomized treatment. 4) The *modified ITT (mITT)* analysis set (primary efficacy analysis set) consisted of all randomized participants who received any amount of study drug who had a post-baseline value of urine sorbitol, ATIII, and ICARS total score (for participants ≥ 4 years old).

Treatment assignment was based on the randomized treatment. 5) The *Pharmacokinetic (PK)* analysis set consisted of all participants who received at least one dose of epalrestat and had at least one PK sample post study drug administration. Treatment assignment was based on the treatment actually received. The PK analysis will be reported separately. 6) The *Per Protocol (PP)* analysis set consisted of all randomized participants who completed the study without any major protocol deviations that may affect the analyses. Treatment assignment was based on the treatment actually received. Safety, ITT, and mITT analysis sets were identical and included all 38 randomized participants

For categorical variables, summary tabulations of the number and percentage of participants within each category of the parameter were presented. Percentage calculations were based on non-missing data, unless otherwise specified. If there were missing values, the number missing was presented, but without a percentage. For continuous variables, the number of participants, mean, standard deviation (SD), median, 25th (Q1) and 75th (Q3) percentiles, minimum, and maximum values were presented. All statistical tests comparing treatment groups were conducted at the 2-sided, 0.05 level of significance, unless otherwise specified. Summary statistics for each treatment group were presented, as well as two-sided 95% CI comparing groups were provided.

The primary endpoint, a multi-component endpoint encompassing urine sorbitol, ATIII, and the ICARS total score was assessed at the Month 15 visit in the mITT (primary), and ITT (secondary) analysis sets. The primary analysis included participants with evaluable Month 15 rank-sum data (18 epalrestat and 16 placebo), and a supplemental analysis applied the prespecified missing data rules to all 38 participants. For the supplemental rank analysis, participants who died or were hospitalized before Month 15 were ranked using the prespecified clinical hierarchy. Other missing Month 15 values were imputed using last observation carried forward (LOCF). The primary efficacy hypothesis was defined as: No treatment effect in pediatric participants with PMM2-CDG (H_0_) and Treatment effect in pediatric participants with PMM2-CDG (H_1_). The hypothesis tested a multi-component endpoint of change from baseline in urine sorbitol (ULN), ATIII, and ICARS total score using the rank-sum test^13^. The change from baseline in each component was ranked from best to worst, then the sum of the three ranks was calculated. For urine sorbitol and ICARS total score, a decrease represents an improvement. Therefore, lower values of change represent best values and were ranked the lowest. For ATIII, an increase (higher value) represents an improvement. Since the ICARS can only be administered to participants ≥ 4 years of age, the ICARS was not administered to participants < 4 years old. Instead, the rank-sum was calculated as the sum of the ranks of the two available components (urine sorbitol and ATIII).

The secondary efficacy hypothesis for each secondary endpoint was defined as: No treatment effect on the secondary endpoint in pediatric participants with PMM2-CDG (H_0_) and Treatment effect on the secondary endpoint in pediatric participants with PMM2-CDG (H_1_). The hypothesis tests involved data obtained at Month 15 using the rank-sum test^13^. The change from baseline in each endpoint was ranked from best to worst, then the sum of the ranks was calculated.

#### Principal Investigators (PIs)

The study was conducted at a single center, i.e., Mayo Clinic in Rochester, Minnesota. Originally, Dr. Morava was the PI, and Dr. Patterson was one of the sub-investigators at the Mayo Clinic. Dr. Patterson replaced Dr. Morava as the PI in February 2024, when Dr. Morava left for Mount Sinai in New York, NY. The plan was to initiate Mount Sinai as a second site to conduct study visits after open-label transition and the protocol was amended to accommodate this change. However, before Mount Sinai could be initiated, the study was terminated due to a determination of futility by the DMC.

#### Patient and public involvement

CDG-CARE (Community Alliance and Resource Exchange) organization was involved in the design, conduct, recruitment, and reporting of the trial. Trial results were shared at the 2026 CDG Scientific & Family Conference (Orlando, FL).

#### Data Monitoring Committee (DMC) oversight

After the first interim analysis at 6 months, conducted on 14 November 2023, the second interim analysis was conducted on 12 March 2024, when 65% of participants had reached the 9 Month study visit. The DMC determined that the trial was safe to continue and recommended that each study participant continue their randomly assigned treatment until their Month 15 visit, at which time, a transition to open-label epalrestat could be made available. Per its charter, the DMC continued to review safety data on a monthly basis and efficacy data on a quarterly basis. On 6 August 2024, the DMC recommended notifying all participants that there was no signal of efficacy in epalrestat-treated participants and, although not statistically significant, there was a slightly higher prevalence of serious TEAEs in the epalrestat group. Subsequently, the Sponsor decided to terminate the study on 8 August 2024. Following termination, final visits were generally conducted remotely; therefore, the in-person component assessments required for the primary endpoint were unavailable for some participants. Database lock was performed on 19 November 2024.

### Liver Assessment by Transient Elastography (FibroScan)

Hepatic stiffness was evaluated in all 42 screened participants (age range 2-15 years) using vibration-controlled transient elastography (VCTE), performed on a FibroScan® 630 Expert (Echosens, Paris, France). All examinations were conducted and interpreted at a single center by a nurse practitioner and physician investigator. Where clinically feasible, participants were asked to fast for a minimum of three hours prior to the examination. Six participants (14%) were dependent on continuous enteral nutrition via gastrostomy tube (G-tube) and were unable to fast; their examinations were performed without interruption of feeds. Participants were positioned supine with the right arm raised above the head in maximal abduction, the right leg crossed over the left, and the trunk gently curved into a slight lateral flexion toward the left to maximize widening of the right intercostal spaces and optimize probe access to the right hepatic lobe. Probe selection (S, M, or XL) was based on individual participant body habitus.

A minimum of 10 valid reads were obtained per participant. Measurement reliability was defined as an interquartile range-to-median ratio (IQR/M) of less than 25%. The median liver stiffness measurement (LSM), expressed in kilopascals (kPa), was used for interpretation.

Liver stiffness was interpreted as follows: LSM ≤ 7 kPa indicated no significant fibrosis (F0–F1); 7 < LSM ≤ 12 kPa indicated intermediate fibrosis (F2–F3); and LSM > 12 kPa indicated severe fibrosis or cirrhosis (F4). The eligibility threshold of LSM ≤ 7 kPa was established a priori by the investigators. Participants with LSM > 7 kPa were deemed ineligible for enrollment.

### Adverse events

Adverse event (AE) verbatim terms on electronic Case Report Forms (eCRFs) were mapped to preferred terms (PT) and system organ classes (SOC) using MedDRA. AE severity grade was categorized using the National Cancer Institute Common Terminology Criteria for Adverse Events (NCI CTCAE, Version 5).

TEAEs were defined as any AE with a start date on or after the date of first administration of study drug through 30 days after the last administration of study drug. TEAEs were determined to have occurred during the double-blind period if the AE start date occurred prior to the first open-label dose. If it could not be determined whether an AE was treatment-emergent due to a partial onset date, then it was counted as TEAE.

### Individual primary endpoint component analyses

The prespecified primary efficacy analysis evaluated change from baseline to Month 15 for the multi-component rank-sum endpoint. The analysis was conducted in 18 epalrestat and 16 placebo participants and a supplemental analysis using the prespecified missing data rules was conducted in all 38 participants. Analyses of the primary endpoint components at visits other than Month 15 were specified in the statistical analysis plan as nominal, descriptive, and exploratory. Following early termination, Month 15 visits were mostly conducted remotely and did not include the in-person assessments required for the primary endpoint components (urine sorbitol, ATIII, and ICARS). Month 12 was the last scheduled in-person visit with observed component data available for most participants, and was selected post hoc for focused presentation of these exploratory component analyses. For participants missing Month 12 values (6 for urine sorbitol and ATIII, and 4 for ICARS), last observation carried forward (LOCF) imputation was used. Changes from baseline to Month 12 between treatment groups were assessed using the exact two-sided Mann-Whitney U test. Hodges-Lehmann estimates with 95% confidence intervals (CI) were calculated.

### Association of liver FibroScan with biochemical markers

The associations between liver stiffness measurement (LSM) by FibroScan (vibration-controlled transient elastography) and five biochemical markers (alanine aminotransferase [ALT], aspartate aminotransferase [AST], ATIII, Factor XI, and albumin) were assessed by Spearman’s rank correlation with Benjamini-Hochberg false discovery rate (FDR) correction across markers (significance at adjusted *p* < 0.05). One screen failure participant missing paired biochemical assessments was excluded from the analyses. Analyses were conducted in R.

### Exploratory genotype-based identification of epalrestat responders

Severe loss-of-function (LOF) variants were considered non-rescuable, as no functional protein is available for G16BP-mediated chaperone rescue^14–16^. Other variants were classified as likely rescuable, borderline, or likely-nonrescuable by crystal structure-based analysis using PDB 7O4G^17^, the PMM2 homodimer co-soaked with G16BP. Crystallographic waters were retained, and all measurements were performed in a single session using FreeSASA and DSSP. Measurements were pinned to chain B as the home protomer, with chain A’s G16BP used for the intramolecular geometry. Distances reported are sidechain-to-target (nearest heavy atom), with waters retained for water-mediated contact analysis. Interface burial computed as ΔSASA = SASA (monomer) – SASA (dimer). Borderline variant assignments were cross-checked by two independent large language models (OpenAI GPT-5.4 and Google Gemini 3.1 Pro), each prompted with the same structural metrics and classification rule. Of 72 variants outside the anchor set, the two models agreed on 49; the 23 disagreements were adjudicated manually against the structural evidence. No model was trained, fine-tuned, or used to predict amenability; the classification rule is deterministic and derives from the structural metrics and the trial-cohort anchors.

Under the strict classifier, participants with at least one likely rescuable variant were predicted as responders. Under the permissive classifier, participants with at least one likely rescuable or borderline variant were predicted as responders.

Statistical comparisons used the same approach described above. For comparison of ΔICARS in predicted responders (n=3 per group), the highest achievable confidence level (90%) was reported, as a 95% CI was not achievable at this sample size. |Cliff’s δ| was additionally reported in this case.

### Leave-one-out analysis

A leave-one-out analysis was performed in the permissive classifier subgroup. Each of the 15 participants (7 placebo, 8 epalrestat) was sequentially removed. The exact two-sided Mann-Whitney U test was performed, and Hodges-Lehmann median differences with 95% CI, and |Cliff’s δ| were calculated. Analysis was performed using Python.

### Baseline ICARS threshold sensitivity analysis

The sensitivity analysis was performed across nine baseline ICARS cutoffs (60, 65, 70, 75, 80, 85, 89, 90, and 95). At each cutoff, participants with baseline ICARS at or above the threshold were excluded. Statistical comparisons used the same approach described above.

## Results

### Participants

Forty-two participants with PMM2-CDG were screened for the study (Figure 1). Four participants were screen failures (FibroScan > 7 kPa), and 38 participants were randomized to treatment – 19 to placebo and 19 to epalrestat (Supplementary Table 1). All 38 participants received at least one dose of their randomized treatment and had at least one post-baseline urine sorbitol and ATIII value. All participants aged ≥ 4 years had at least one post-baseline ICARS score. All participants received physical therapy.

**Figure 1.**
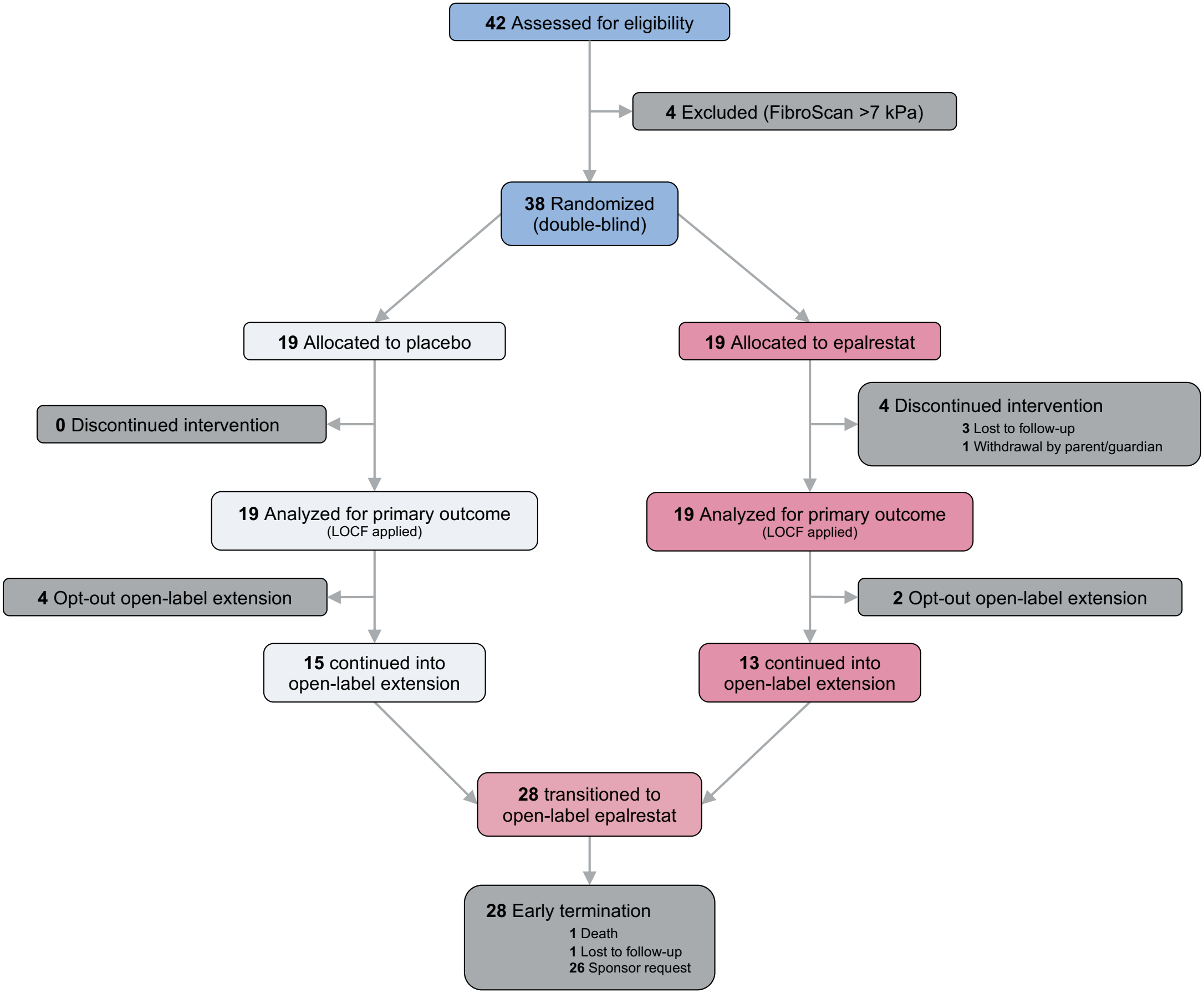
CONSORT flow diagram. CONSORT, Consolidated Standards of Reporting Trials; LOCF, last observation carried forward.

Similar demographic and baseline characteristics were observed in the treatment and placebo groups. In the placebo group, the mean age was 7.6 ± 4.2 years and ranged from 2 to 15 years; 15 participants (78.9%) were male, most participants were White (89.5%) and identified as Not Hispanic or Latino (84.2%) (Supplementary Table 2). Mean weight was 27.6 ± 16.5 kg (range 9.4-69.8 kg), mean ICARS total score was 64.8 ± 24.8, mean total NPCRS score was 20.1 ± 7.4 (range 10-37), mean urine sorbitol was 10.6 ± 7.2 μmol/mmol of creatinine, mean urine mannitol was 73.1 ± 188.0 μmol/mmol of creatinine, and mean ATIII was 66.9 ± 21.8% (range 34-116%) (Supplementary Table 3). In the epalrestat group, mean age was 8.5 ± 3.8 years and ranged from 2 to 15 years; 13 participants (68.4%) were male, most participants were White (94.7%) and identified as Not Hispanic or Latino (78.9%) (Supplementary Table 2). Mean weight was 27.3 ± 13.6 kg, mean ICARS total score was 66.5 ± 20.9, mean total NPCRS score was 21.9 ± 7.2, mean urine sorbitol was 17.7 ± 27.9 μmol/mmol of creatinine, mean urine mannitol was 70.6 ± 217.3 μmol/mmol of creatinine, and mean ATIII was 58.6 ± 22.0% (Supplementary Table 3). After Month 15, 28 participants transitioned to open-label epalrestat; 13 of these received drug for an additional 3 months and reached the Month 18 visit. All 38 participants discontinued randomized treatment before Month 24: 32 owing to sponsor termination, 4 lost to follow-up, 1 death, and 1 withdrawal at parental request.

### Efficacy

The multi-component analysis, comprising change in urine sorbitol, ATIII activity, and ICARS total score, did not demonstrate a statistically significant treatment difference (16 of 19 placebo participants and 18 of 19 epalrestat participants; Hodges-Lehmann = -4.0, 95% CI -16.5 to 11.0, *p* = 0.626) (Supplementary Table 4). A supplemental analysis applying the prespecified missing data rules to all 38 participants was also not statistically significant (Hodges-Lehmann = -5.0, 95% CI -19.0 to 7.5, *p* = 0.444) (Supplementary Table 5). No secondary endpoint reached statistical significance, and because the primary endpoint was not met, secondary comparisons were nominal, descriptive, and exploratory under the prespecified testing hierarchy (Supplementary Table 6). Since most participants had their last in-person visit at Month 12, per-component analyses were performed using Month 12 values (Figure 2). In the subsections that follow, we examine each component and discuss its limitations.

**Figure 2.**
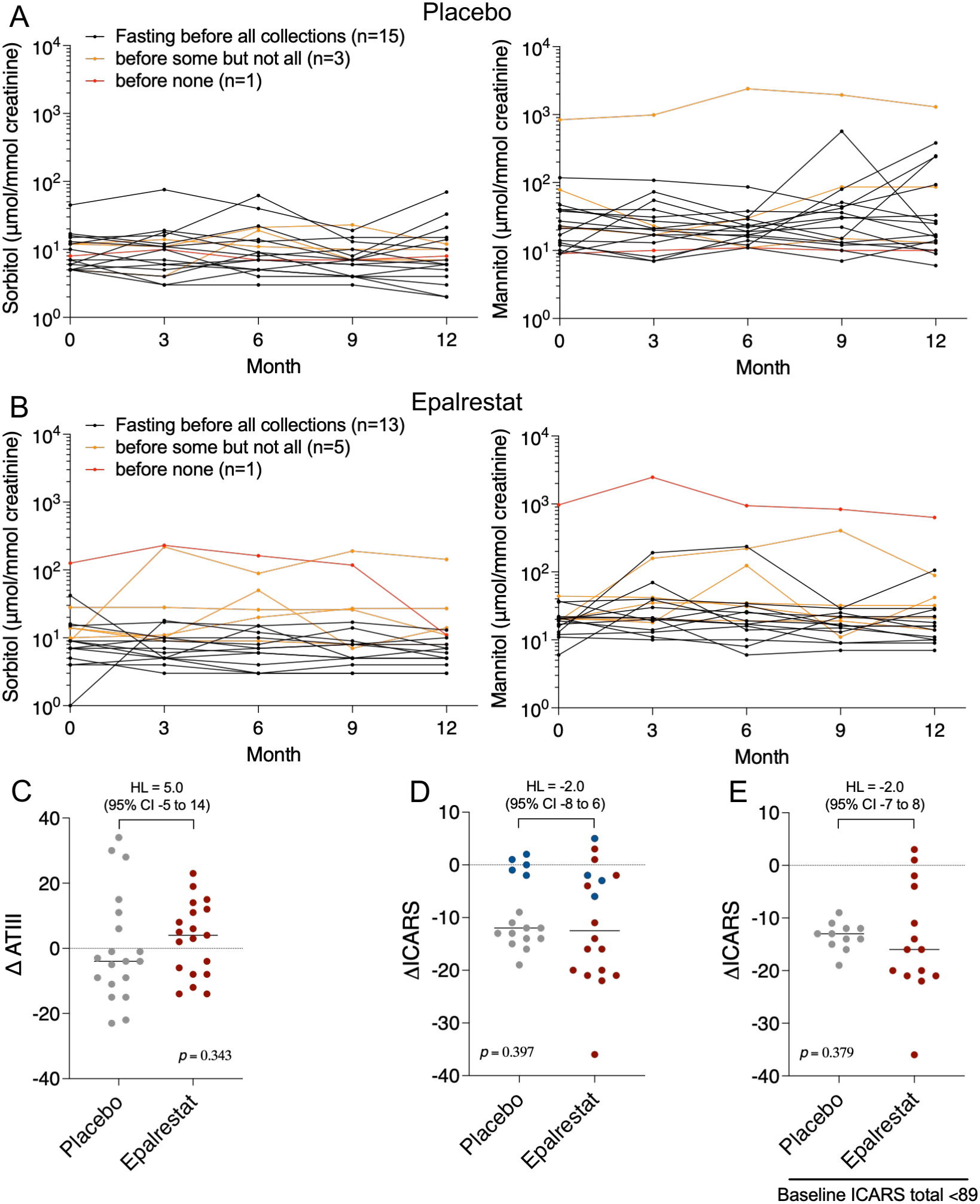
Examination of each primary endpoint component. (A, B) Urine sorbitol and mannitol measurements across 5 visits (baseline, Month 3, 6, 9, and 12) in the placebo group (A) and the epalrestat group (B). Left = sorbitol, right = mannitol. Black, reported fasting before all collections; orange, before one or more but not all collections; red, before none. Fasting = no food or non-water beverage within 4 hours before collection. The y-axes are log scale. (C) The difference in change in antithrombin III activity from baseline (ΔATIII) between the two treatment groups (n = 19 per group). Hodges-Lehmann (HL) = 5.0, 95% CI -5 to 14, exact two-sided Mann-Whitney U test *p* = 0.343. (D) The difference in change in International Cooperative Ataxia Rating Scale (ΔICARS) between the two treatment groups (placebo n = 16; epalrestat n = 18). HL = -2.0, 95% CI -8 to 6, exact two-sided Mann-Whitney U test *p* = 0.397. Blue: participants with baseline ICARS total score ≥ 89 (placebo n = 5; epalrestat n = 4). (E) The difference in ΔICARS between the two treatment groups after excluding participants with baseline ICARS total score ≥ 89 (Placebo n = 11; epalrestat n = 14). HL = -2.0, 95% CI -7 to 8, exact two-sided Mann-Whitney U test *p* = 0.379. (C-E) Change from baseline to Month 12 (last observation carried forward [LOCF] applied).

#### Urine polyols

Urine sorbitol and mannitol levels are found to be elevated in more than 60% of PMM2-CDG patients, and urine sorbitol levels in particular are associated with the disease severity^5^. Epalrestat inhibits aldose reductase, which converts glucose to sorbitol. In N-of-1 trials, with epalrestat treatment, both the sorbitol and mannitol levels nearly normalized. Based on the mechanism of epalrestat and previous observations, urine sorbitol was included in the primary endpoint and urine mannitol was additionally measured.

The difference between treatment groups was not statistically significant (Mannitol: Hodges-Lehmann = -2.0, 95% CI -24 to 11, *p* = 0.702; Sorbitol: Hodges-Lehmann = -2.0, 95% CI -6 to 1, *p* = 0.235). The participants were asked to fast for at least 4 hours before urine collection; however, fasting was not achieved consistently: 10 out of 38 participants (26%) reported consuming food or a non-water beverage within 4 hours before at least one urine collection (Figure 2A, B). Mannitol was the more variable of the two polyols. The standard deviation of urine mannitol across five visits (baseline, Month 3, 6, 9, and 12) ranged widely, from 0.7 to 661.5 μmol/mmol in the placebo group (Supplementary Figure 1A) and from 0.8 to 739.4 μmol/mmol in the epalrestat group (Supplementary Figure 1B). Variability persisted even among participants reporting consistent fasting (Figure 2A, B). Of the 28 such participants, 5 showed a mannitol standard deviation exceeding 90 μmol/mmol while the remaining 23 showed values below 29 μmol/mmol. The standard deviation of urine sorbitol also varied, though not as widely as that of mannitol, ranging from 0.8 to 23.2 μmol/mmol in the placebo group (Supplementary Figure 1A) and from 0.5 to 83.7 μmol/mmol in the epalrestat group (Supplementary Figure 1B). Because fasting status could not be verified, residual dietary influence on sorbitol cannot be excluded.

#### ATIII

ATIII is a liver-synthesized glycoprotein often deficient in individuals with PMM2-CDG^18^. In contrast to other glycosylated biomarkers such as transferrin, which can undergo spontaneous normalization^19^, ATIII activity is relatively stable over time, supporting its use as an efficacy marker^18^. Because ATIII activity is expected to increase with epalrestat treatment, it was included as a component of the primary endpoint. Median change in ATIII activity from baseline (ΔATIII) was -4.0% (IQR 22) in the placebo group and 4.0% (IQR 20) in the epalrestat group (Figure 2C). The difference was not statistically significant (Hodges-Lehmann = 5.0, 95% CI -5 to 14, *p* = 0.343).

#### ICARS

The change in ICARS total score (ΔICARS) was calculated for participants aged ≥ 4 years with available scores (16 placebo participants and 18 epalrestat participants) (Supplementary Table 7). The median ΔICARS was -12 in the placebo group and -12.5 in the epalrestat group, with no statistically significant difference between groups (Hodges-Lehmann = -2.0, 95% CI -8 to 6, *p* = 0.397) (Figure 2D).

While most participants in the placebo group showed improvement, five showed minimal change (ΔICARS between -2 and +2). The 11 participants who showed improvement had baseline ICARS total scores ranging from 18 to 79, while the five with minimal change had scores ranging from 89 to 97. Clinical review indicated that these five participants were non-verbal and autistic with severe intellectual disability, and could not reliably understand or perform the scale’s required tasks (Supplementary Table 8). The near-zero ΔICARS in these participants may therefore reflect limited responsiveness of the ICARS rather than absence of underlying clinical change. Accordingly, participants with baseline ICARS total scores of 89 or higher were excluded from subsequent post hoc exploratory ICARS analyses.

Following exclusion of 5 of 16 participants in the placebo group and 4 of 18 in the epalrestat group, the median ΔICARS was -13 in the placebo group and -16 in the epalrestat group (Figure 2E). Despite higher median improvement in the epalrestat group, the difference did not reach statistical significance (Hodges-Lehmann = -2.0, 95% CI -7 to 8, *p* = 0.379), with considerable variability in the epalrestat group (SD = 10.7). Moreover, 4 of 14 participants in the epalrestat group showed less improvement or worsening than any participant in the placebo group.

In addition to the primary baseline ICARS cutoff of 89, sensitivity analyses were performed across eight additional thresholds (60 to 95). The comparison was non-significant at every threshold, with Hodges-Lehmann estimates ranging from -2.0 to -6.0 and *p*-values ranging from 0.306 to 0.700 (Supplementary Figure 2).

Notably, 6 of 14 epalrestat participants (42.9%) achieved an improvement of 20 or more points, compared with none in the placebo group, raising the possibility of a subpopulation that may benefit from epalrestat treatment.

### Safety

Overall compliance was 89.6 ± 15.9% in the placebo group and 87.1 ± 17.6% in the epalrestat group. Compliance < 80% was reported for 3 participants on placebo (15.8%) and 4 participants on epalrestat (21.1%) (Supplementary Table 9). During the double-blind phase, 201 treatment-emergent adverse events (TEAEs) were reported across all 19 participants (100%) in the placebo group, and 208 TEAEs across all 19 participants (100%) in the epalrestat group (Supplementary Table 10). The majority of TEAEs were mild to moderate in severity: 194 of the 201 TEAEs (96.5%) in the placebo group and 184 of the 208 TEAEs (88.5%) in the epalrestat group were graded 1 or 2. Six serious TEAEs were reported in 4 placebo participants (21.1%), compared with 25 serious TEAEs in 8 epalrestat participants (42.1%) (Figure 3A). No serious TEAE in either group was considered treatment-related (Supplementary Table 10). Notably, 17 of the 25 serious TEAEs occurred in a single participant (MAY-022) (Figure 3B). Excluding this participant resulted in 8 serious TEAEs for 7 epalrestat participants (Figure 3C). The most common serious TEAEs in both groups were infections and infestations (placebo n=3, [E]=4; epalrestat n=5, [E]=13). During the OLE, 38 TEAEs were reported in 18 of 28 participants, including 4 serious TEAEs in 3 participants (Supplementary Table 11). Participant MAY-022 died due to pulmonary emboli shortly after entering the OLE.

**Figure 3.**
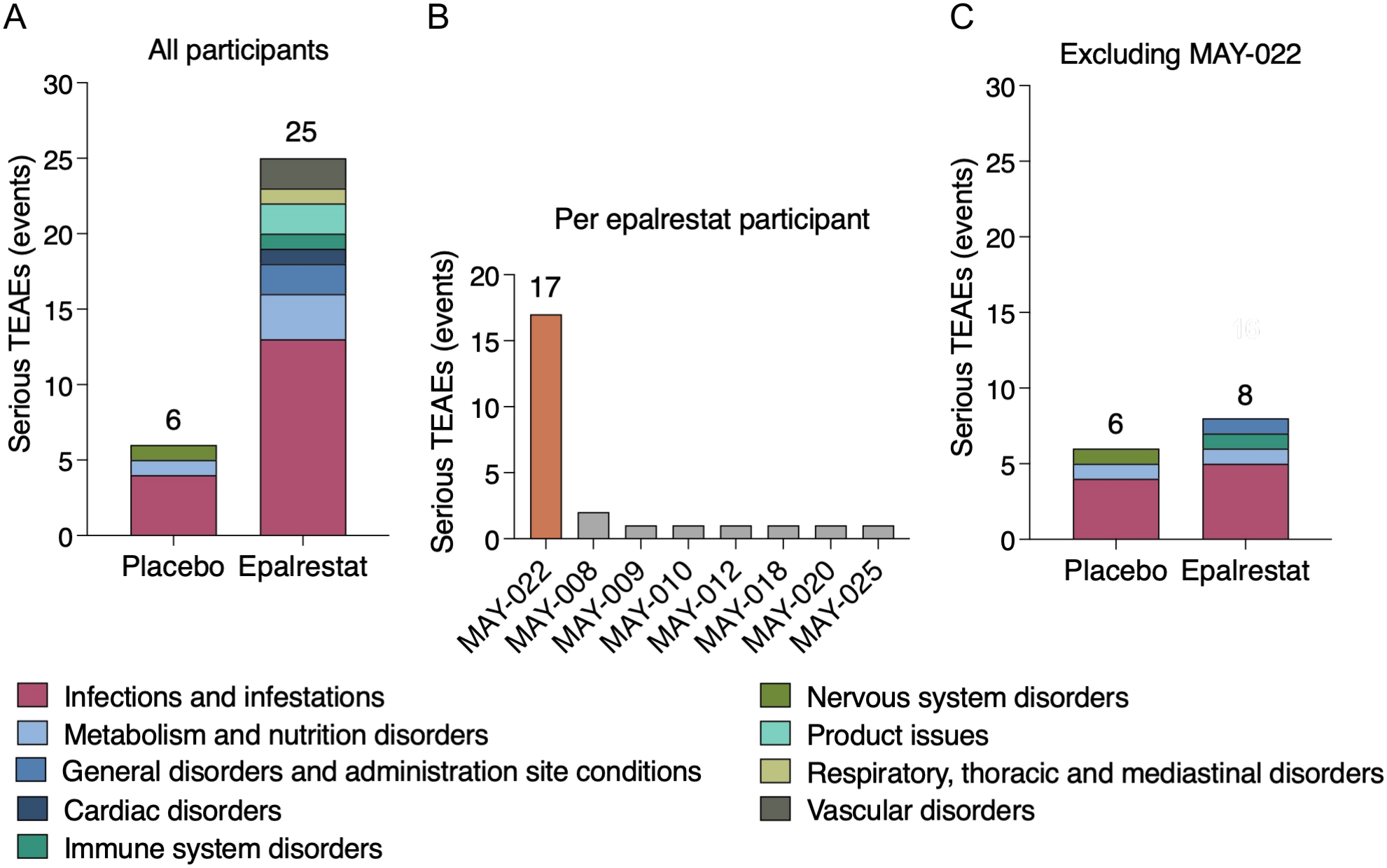
Safety. (A) The number of serious treatment-emergent adverse events (TEAEs) in the two treatment groups. Placebo: 6 events in 4 participants; epalrestat: 25 events in 8 participants. (B) The number of serious TEAEs per participant in the epalrestat group. (C) The number of serious TEAEs after excluding the participant MAY-022 (17 events). Placebo: 6 events in 4 participants; epalrestat 8 events in 7 participants. (A, C) Colors indicate System Organ Class.

### Exploratory analyses

Although the trial did not meet its primary endpoint, two exploratory analyses provided additional insight. We first examined associations between liver FibroScan measurements obtained for eligibility screening and biochemical markers of hepatic function. We then identified an epalrestat-responsive subgroup through *PMM2* genotype-based stratification.

#### Association of liver stiffness with biochemical markers

Because of potential hepatotoxicity with epalrestat, liver FibroScan assessment was added to the trial’s exclusion criteria to assess liver health^9,10^. Four of 42 screened participants had liver fibrosis and were excluded from randomization. Forty-one participants with available paired biochemical assessments were included in the analysis of association between liver stiffness and biochemical markers of hepatic function. Median LSM was 4.7 kPa (range 2.1–10.4). Median values of biochemical markers were: ALT 37 U/L (IQR 41), AST 40 U/L (IQR 21), ATIII 66% (IQR 33), Factor XI 60% (IQR 18), and albumin 4.3 g/dL (IQR 0.5) (Supplementary Table 12). ALT showed the strongest correlation with liver stiffness (ρ = 0.53, FDR *p* = 0.002), followed by AST (ρ = 0.37, FDR *p* = 0.028) (Figure 4A and B). Both coagulation markers correlated inversely: Factor XI (ρ = -0.40, FDR *p* = 0.025) and ATIII (ρ = -0.34, FDR *p* = 0.039) (Figure 4C and D). Albumin showed no association (ρ = 0.14, FDR *p* = 0.382) (Figure 4E). Stratifying by fibrosis severity (no significant fibrosis, LSM ≤ 7 kPa, n = 38; intermediate fibrosis, 7 < LSM ≤ 12 kPa, n = 3), median ALT and AST rose with stiffness (35 to 63 U/L and 36.5 to 58 U/L, respectively), while Factor XI and ATIII fell (61% to 42% and 66% to 46%) (Supplementary Table 13). Albumin was stable. Only Factor XI reached significance between groups (*p* = 0.033). The results should be interpreted with caution given the small number of participants with LSM > 7 kPa (n=3).

**Figure 4.**
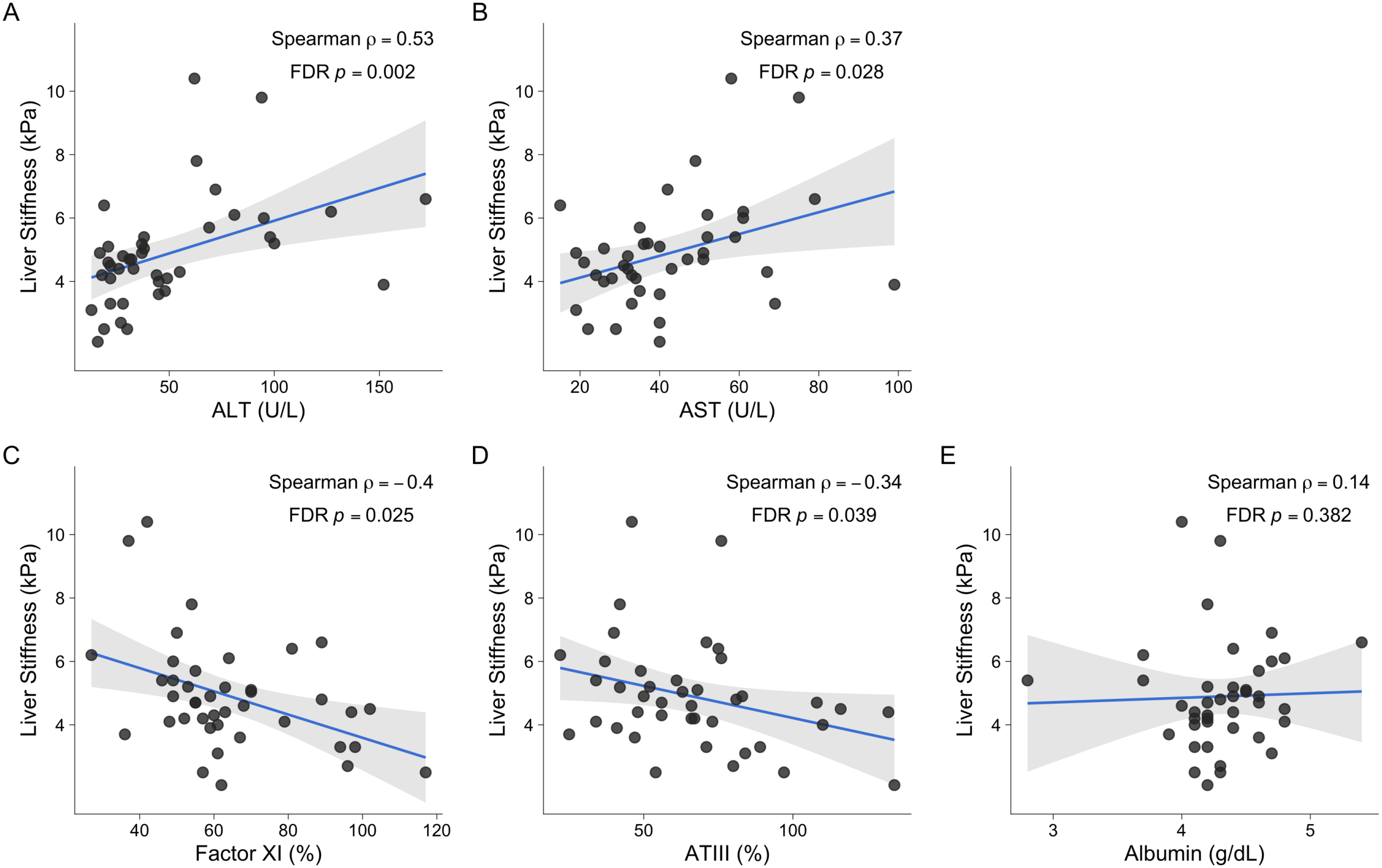
Association of liver FibroScan with biochemical markers. (A, B) Liver enzymes showed positive correlations: alanine aminotransferase (ALT) (Spearman ρ = 0.53, *p* = 0.0004, FDR-adjusted *p* = 0.002); aspartate aminotransferase (AST) (ρ = 0.37, *p* = 0.017, FDR-adjusted *p* = 0.028). (C, D) Coagulation markers showed inverse correlations: Factor XI (ρ = -0.40, *p* = 0.010, FDR-adjusted *p* = 0.025); antithrombin III (ATIII) (ρ = -0.34, *p* = 0.031, FDR-adjusted *p* = 0.039). (E) Albumin was not significantly associated (ρ = 0.14, *p* = 0.382, FDR-adjusted *p* = 0.382). n = 41; blue line, linear fit; shaded band, 95% CI.

#### Exploratory genotype-based identification of epalrestat responders

The heterogeneity in ΔICARS in epalrestat participants (Figure 2E) prompted a post hoc analysis to identify predictors of treatment response. Because not all *PMM2* variants are expected to be amenable to G16BP-mediated chaperone rescue, for example those disrupting G16BP binding or catalytic function, we hypothesized that participants’ *PMM2* genotypes might distinguish epalrestat responders from non-responders, thereby explaining the variability in treatment response observed above.

Twenty-seven distinct variants were identified across participants (Supplementary Figure 3). Seven severe LOF variants, including the most common p.Arg141His, were predicted non-rescuable (Supplementary Table 14)^14–16^. For the other 20 variants, structural analysis based on PDB 7O4G was conducted to classify the variants into three categories: likely rescuable (n = 2), borderline (n = 6), and likely non-rescuable (n = 12)^17^. The structural analysis and structural rationale are presented in Supplementary Table 15. We assumed that a response to epalrestat requires at least one allele amenable to G16BP-mediated chaperone rescue.

Following the strict classifier of rescuable variants, 3 of 11 placebo participants and 3 of 14 epalrestat participants were predicted responders (Figure 5A). Among the predicted responders, 5 participants were compound heterozygous and one was homozygous for p.Ala108Val (Supplementary Tables 7 and 14). The median ΔICARS was -14 in the placebo subgroup and -22 in the epalrestat subgroup. Although the small sample size in this subgroup (n = 3 per group) precludes formal statistical inference at conventional thresholds, the predicted responder subgroup showed complete separation between treatment groups (|δ| = 1.0, Hodges-Lehmann = - 11.0, 90% CI -27 to -5, *p* = 0.100). All three epalrestat-treated participants had a greater reduction in ICARS than any of the three placebo-treated participants.

**Figure 5.**
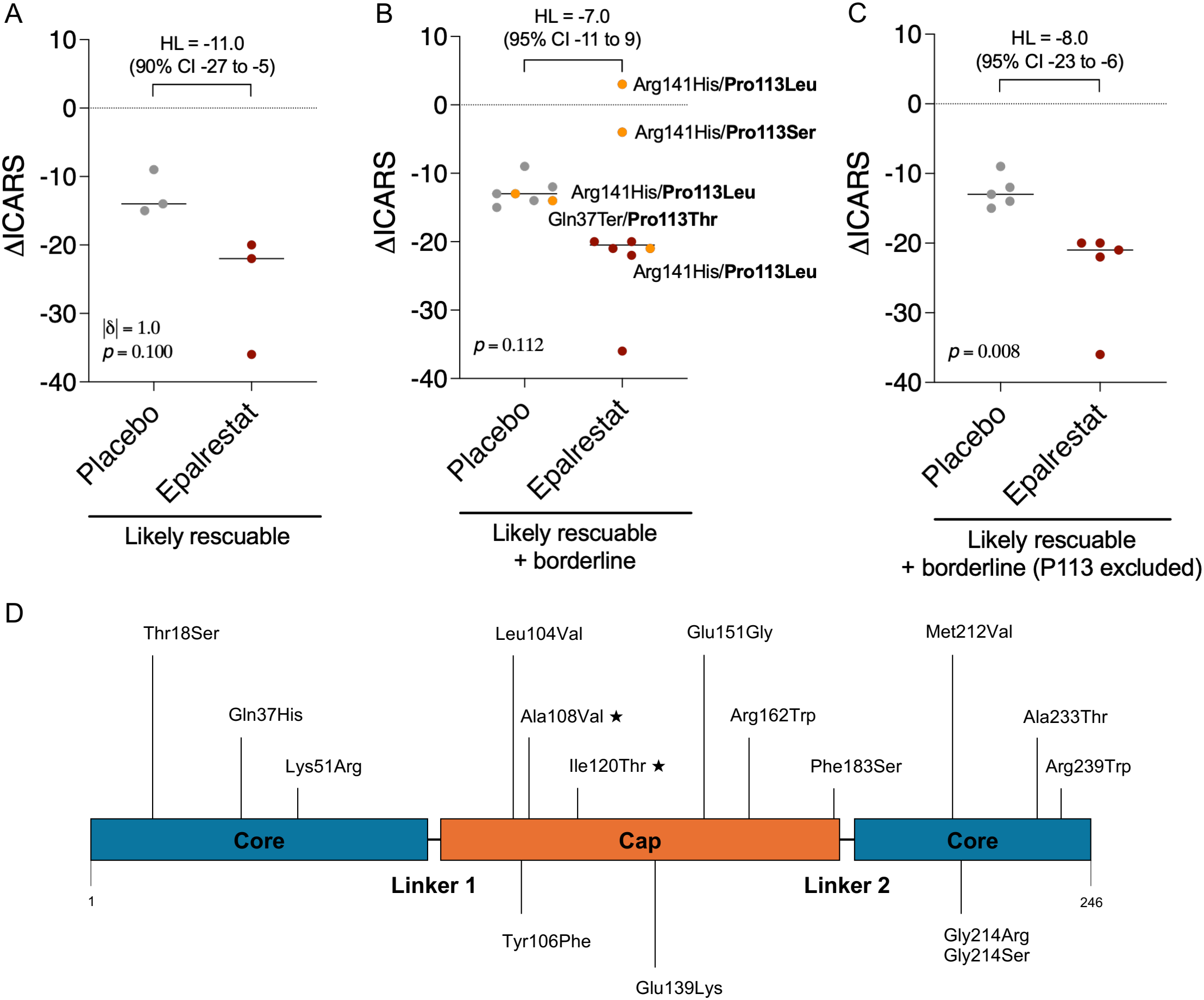
Genotype-based identification of epalrestat responders. (A-C) The difference in change in International Cooperative Ataxia Rating Scale (ΔICARS) between the two treatment groups (baseline ICARS <89). (A) Only including participants with at least one likely rescuable variant (n = 3 per group). |Cliff’s δ| = 1.0, Hodges-Lehmann (HL) = -11.0, 90% CI -27 to -5, exact two-sided Mann-Whitney U test *p* = 0.100. (B) Including participants with at least one likely rescuable or borderline variant (Placebo n = 7; Epalrestat n = 8). HL = -7.0, 95% CI -11 to 9, exact two-sided *p* = 0.112. Orange: participants with Pro113 variants. (C) Including participants with at least one likely rescuable or borderline variant except Pro113 variants (n = 5 per group). HL = -8.0, 95% CI -23 to -6, exact two-sided *p* = 0.008. (D) Predicted likely rescuable variants (trial cohort and Briso-Montiano et al. 2022). Human Genome Variation Society (HGVS) protein numbering follows NP_000294.1. ★ = variant also observed in the trial cohort.

Based on the permissive classifier, including borderline variants, 7 of 11 placebo participants and 8 of 14 epalrestat participants were predicted responders (Figure 5B). Nine participants carrying borderline variants were compound heterozygous carriers of a severe LOF variant and a borderline variant (Supplementary Tables 7 and 14). The median ΔICARS was -13 in the placebo subgroup and -20.5 in the epalrestat subgroup. Six of the 8 participants in the epalrestat subgroup (75%) showed greater reduction in ΔICARS than any participant in the placebo group; however, the difference in ΔICARS between the two treatment groups was not statistically significant (Hodges-Lehmann = -7.0, 95% CI -11 to 9, *p* = 0.112). A leave-one-out sensitivity analysis identified two participants as the ones whose exclusion shifted the comparison from non-significant to significant (Hodges-Lehmann = -8.0, 95% CI -12 to -5, *p* = 0.024) (Supplementary Figure 4). No other participant in either treatment group produced a comparable shift in the estimate. The 2 participants were epalrestat-treated and compound heterozygous for Pro113 variants, specifically Arg141His/Pro113Leu (ΔICARS = +3) and Arg141His/Pro113Ser (ΔICARS = -4). Another epalrestat-treated participant with a Pro113 variant was compound heterozygous for Arg141His/Pro113Leu (ΔICARS of -21) (Figure 5B). Two participants in the placebo group with a Pro113 variant (Arg141His/Pro113Leu and Gln37Ter/Pro113Thr) showed improvement consistent with the placebo group distribution (ΔICARS of -13 and -14, respectively).

After excluding participants with a Pro113 variant, 5 of 11 placebo and 5 of 14 epalrestat-treated participants remained for comparison. The median ΔICARS was -13 in the placebo subgroup and -21 in the epalrestat subgroup (Figure 5C). The difference in ΔICARS between the two treatment groups was statistically significant (Hodges-Lehmann = -8.0, 95% CI -23 to -6, *p* = 0.008). Sensitivity analysis was performed across eight additional baseline ICARS exclusion thresholds (60 to 95). In the likely rescuable subgroup, ΔICARS was completely separated between treatment groups at every threshold (|δ| = 1.0), although the small sample size (n ranged from 3 vs 3 to 3 vs 2) precluded statistical significance (*p* = 0.100–0.200). Including borderline variants except Pro113 variants, the difference in ΔICARS was significant at every threshold (*p* = 0.008 for cutoffs 95–75; *p* = 0.029 for 70–60), with a constant Hodges-Lehmann estimate of -8.0 (Supplementary Figure 2).

We also analyzed additional *PMM2* variants reported in the literature^17^ and stratified them into the three categories based on their predicted amenability (Supplementary Table 16). All rescuable variants following the strict classifier are presented in Figure 5D, which could guide participant selection in future trials.

## Discussion

Epalrestat showed promising results *in vitro* and in N-of-1 trials as a treatment for PMM2-CDG^5,8^, but larger controlled studies were necessary to confirm efficacy and long-term safety. We conducted a randomized, double-blind, placebo-controlled epalrestat trial in 38 pediatric PMM2-CDG participants.

Urine sorbitol and mannitol levels were used as biomarkers; however, measurements may have been influenced by nonstandardized dietary intake and unverifiable fasting status, most markedly for mannitol (Figures 2A, B, and Supplementary Figure 1). As CDG patients frequently experience feeding difficulties and hypoglycemia, prolonged fasting prior to collection was not always feasible. Rather than requiring fasting, future trials should standardize intake prior to urine collection, which would control dietary sugar intake across participants while reducing burden on patients and families. Under standardized conditions, urine sorbitol may provide more consistent measurements than were achievable in this trial.

ATIII showed limited sensitivity as an efficacy biomarker in PMM2-CDG participants within a 12-month treatment period (Figure 2C), necessitating more robust biomarkers for future trials. Garapati *et al*. proposed complement C4 as a biomarker for CDG diagnosis and therapeutic monitoring of individuals with PMM2-CDG^20^. The Man_5_GlcNAc_2_-bearing glycopeptide derived from C4 (Asn^226^) was detected in PMM2-CDG patients but not in healthy controls. In a single patient treated with epalrestat, comparison of samples collected at baseline and after 6 months of treatment showed an approximately 16-fold reduction in the normalized peak area of this glycopeptide. Based on the specificity and sensitivity, complement C4 could be considered for future trials.

This trial demonstrated that ICARS total scores improved in participants receiving the placebo (Figure 2D). This may reflect the physical therapy received by all participants or normal developmental gain. This background improvement makes it more challenging to detect a statistically significant clinical benefit when relying on ΔICARS alone as the efficacy readout, and additional outcome measures should be incorporated alongside ICARS. In addition, because ICARS requires a level of cooperation and communicative ability, the scale showed limited responsiveness in non-verbal autistic participants with severe intellectual disability. A previous study reported a negative correlation between ICARS scores and IQ, supporting the view that ICARS has limited applicability in this population^21^. Future ICARS-based trials in PMM2-CDG should therefore consider a baseline ICARS total score cutoff among the exclusion criteria.

Although MAY-022 met the eligibility criteria for study participation, this participant was highly compromised at study entry. This participant was hospitalized nine times in the year prior to study enrollment, which is a relatively large number of hospitalizations, even in this compromised patient population. The participant’s baseline ICARS total score of 92 also illustrates the disease severity present at enrollment (Supplementary Table 7). The participant was admitted to the hospital due to an upper airway infection a few days after entering the OLE and died shortly thereafter of pulmonary emboli. The participant was not on epalrestat treatment during the hospital admission. The investigator classified the death as unrelated to the study drug, and no causal relationship was established. The final clinical study report identifies the death as the study’s single unanticipated problem involving risk to participants or others and states that the IRB required revised consent language acknowledging that the blood clots could have been related to the medication or the underlying disease. Because a contribution of the study drug to the thrombotic event could not be definitively excluded, thrombotic events should be monitored in future trials. Two exploratory analyses provided additional insight. Liver FibroScan identified unexpected liver fibrosis in 9.5% (4 of 42) of screened participants, none of whom had been considered to have significant liver dysfunction based on routine laboratory testing, supporting liver stiffness assessment as an eligibility criterion. The routine markers nonetheless correlated significantly with liver stiffness across the cohort (Figure 4 and Supplementary Table 12). This suggests that once validated in larger cohorts with paired FibroScan and biochemical measurements, recalibrated CDG-specific thresholds could allow routine markers to identify individuals at risk of fibrosis, reducing reliance on FibroScan and lowering the burden of trial participation on participants and their families.

From the analysis of ICARS total scores, 4 participants in the epalrestat group (compound heterozygotes for Arg141His/Pro113Leu, Arg141His/Gly228Cys, Ser47Leu/Gln33Pro, and Arg141His/Pro113Ser) showed less improvement (or worsening) than any placebo group participant (Figure 2E). We cannot determine whether this reflects disease progression independent of treatment or a worsening of symptoms by epalrestat in participants with particular *PMM2* genotypes, as there was no genotype overlap between these 4 participants and the placebo group with the exception of Arg141His/Pro113Leu. An additional epalrestat-treated participant with Arg141His/Pro113Leu showed a ΔICARS of -21 (Supplementary Table 7), indicating that epalrestat does not uniformly aggravate symptoms in patients with this genotype. Additional participants with ICARS data are needed to resolve this question.

Finally, through crystal structure-based analysis, we stratified variants into three categories based on their predicted amenability (Supplementary Tables 14–16). Aligning with the proposed mechanism of epalrestat redirecting glucose metabolism toward the production of G16BP^6^, the variants disrupting G16BP binding or downstream catalytic function were predicted likely non-rescuable with high confidence. Epalrestat was identified from a drug-repurposing screen using a nematode model of Arg141His/Phe119Leu PMM2-CDG and showed efficacy in Arg141His/Phe119Leu PMM2-CDG patient-derived fibroblasts^4^. Also, thermal stability analyses have demonstrated amenability of Phe119Leu to pharmacological chaperones^7,22^. However, Phe119Leu was predicted likely non-rescuable by our structural analysis. The treatment response *in vivo* may differ from *in vitro* chaperone amenability. In this trial, two participants with Arg141His/Phe119Leu had an available ICARS total score, but neither was informative. The epalrestat-treated participant (MAY-020) had a baseline ICARS total score of 97, and the other participant with Phe119Leu was in the placebo group (MAY-006). We could therefore neither confirm nor exclude an effect of Phe119Leu on epalrestat response *in vivo* (Supplementary Table 7).

Among participants with predicted borderline variants in the epalrestat group, those with Val231Met variant showed ΔICARS of -21 and -20, while those with a Pro113 variant showed a bimodal response as mentioned above. Variable epalrestat response among participants with a Pro113 variant has also been observed in patient-derived fibroblasts^5^. Two fibroblast lines compound heterozygous for Arg141His/Pro113Leu showed improved PMM2 activity with epalrestat, whereas a line compound heterozygous for Gly42Arg/Pro113Leu showed no improvement. Although the Pro113-excluded subgroup reached statistical significance (*p* = 0.008), the subgroup was defined after the leave-one-out sensitivity analysis; the associated *p*-value is therefore descriptive. Participants with borderline variants may still benefit from epalrestat treatment; however, because their responses are likely to be variable, we recommend that future trials use the strict classifier of rescuable variants for participant selection (Figure 5D). Overall, analyses are post hoc and limited by the small number of participants, and the results should be verified in a larger PMM2-CDG cohort.

To our knowledge, this is the first reported randomized double-blind, placebo-controlled trial in PMM2-CDG and the first to incorporate liver FibroScan assessment in this patient population. Although the primary endpoint was not met, the study identified important limitations of the selected efficacy endpoints and biomarkers, providing a framework for improving the design of future PMM2-CDG clinical trials. Importantly, exploratory crystal structure-based genotype analyses identified a subgroup of participants predicted to respond to epalrestat, supporting the hypothesis that therapeutic benefit may depend on the underlying molecular defect. While these findings require prospective validation, they highlight the potential of genotype-guided patient selection and precision medicine approaches in PMM2-CDG. More broadly, our study demonstrates that understanding why a trial does not meet its primary endpoint can be as informative as demonstrating efficacy, particularly in rare diseases where biologically distinct subgroups may respond differently to treatment.

## Data Availability Statement

This trial is registered with ClinicalTrials.gov (NCT04925960, “Oral Epalrestat Therapy in Pediatric Subjects With PMM2-CDG”) (https://clinicaltrials.gov/study/NCT04925960, registered 8 June 2021). The trial protocol, including the statistical analysis plan, is provided in the Materials and Methods section. De-identified participant data, statistical code, and any other materials can be shared with qualified investigators upon reasonable request and with the approval of the trial sponsor, subject to a signed data access agreement.

## Abbreviations

ATIII: Antithrombin III
CDG: Congenital Disorder of Glycosylation
CDT: Carbohydrate-Deficient Transferrin
G16BP: Glucose-1,6-Bisphosphate
ICARS: International Cooperative Ataxia Rating Scale
LSM: Liver Stiffness Measurement
NPCRS: Nijmegen Pediatric CDG Rating Scale
OLE: Open-Label Extension
PMM2: Phosphomannomutase 2
PMM2-CDG: Phosphomannomutase 2 Congenital Disorder of Glycosylation
TEAE: Treatment-Emergent Adverse Event
VCTE: Vibration-Controlled Transient Elastography

## Acknowledgements

The authors thank Marc C Patterson, MD, Connie Kruger, RN, Jade Muller APRN, CNP, MS, Andrew Lavin, Brittany Raab, and Mary Freeman, MS, for their assistance, and CDG CARE for its continued support. The authors sincerely thank the study participants and their parents for their dedication and participation in this clinical trial. We are especially grateful for the time, effort, and travel required to attend study visits, and we recognize that their commitment made this research possible.

## Author Contributions

**Conceptualization:** S.C., E.P., E.M.; **Data Curation:** M.S., J.M., B.K., S.H.; **Formal Analysis:** L.M.K., R.T., B.J., S.H., T.K., W.W., E.P., E.M.; **Funding Acquisition:** T.K., E.P., E.M.; **Investigation:** Q.K.-G.T., M.S., J.M., J.R., B.K., S.H., E.M.; **Methodology:** S.C., J.R., E.P., E.M.; **Project Administration**: B.K.; **Visualization:** L.M.K., R.T., S.C., W.W.; **Writing-original draft:** L.M.K., R.T., E.M.; **Writing-review and editing:** all authors.

## Ethics Declaration

Written informed consent was obtained from each participant’s parent or legally authorized representative/guardian on the participant’s behalf. Study design was approved by the appropriate Institutional Review Board. Data sharing and data analysis was done under IRB numbers Mayo 22-005542 and MSSM 24-01598.

## Declaration of Generative AI and AI-assisted technologies in the manuscript preparation process

During the preparation of this work, the author (W.W.) used OpenAI GPT-5.4 and Google Gemini 3.1 Pro to flag ambiguous borderline *PMM2* variants for manual review. All final classifications were determined by the author based on the structural criteria described in the Materials and Methods section. The authors reviewed and edited the output as needed and take full responsibility for the content of the published article.

---

**Supplementary Figure 1.**
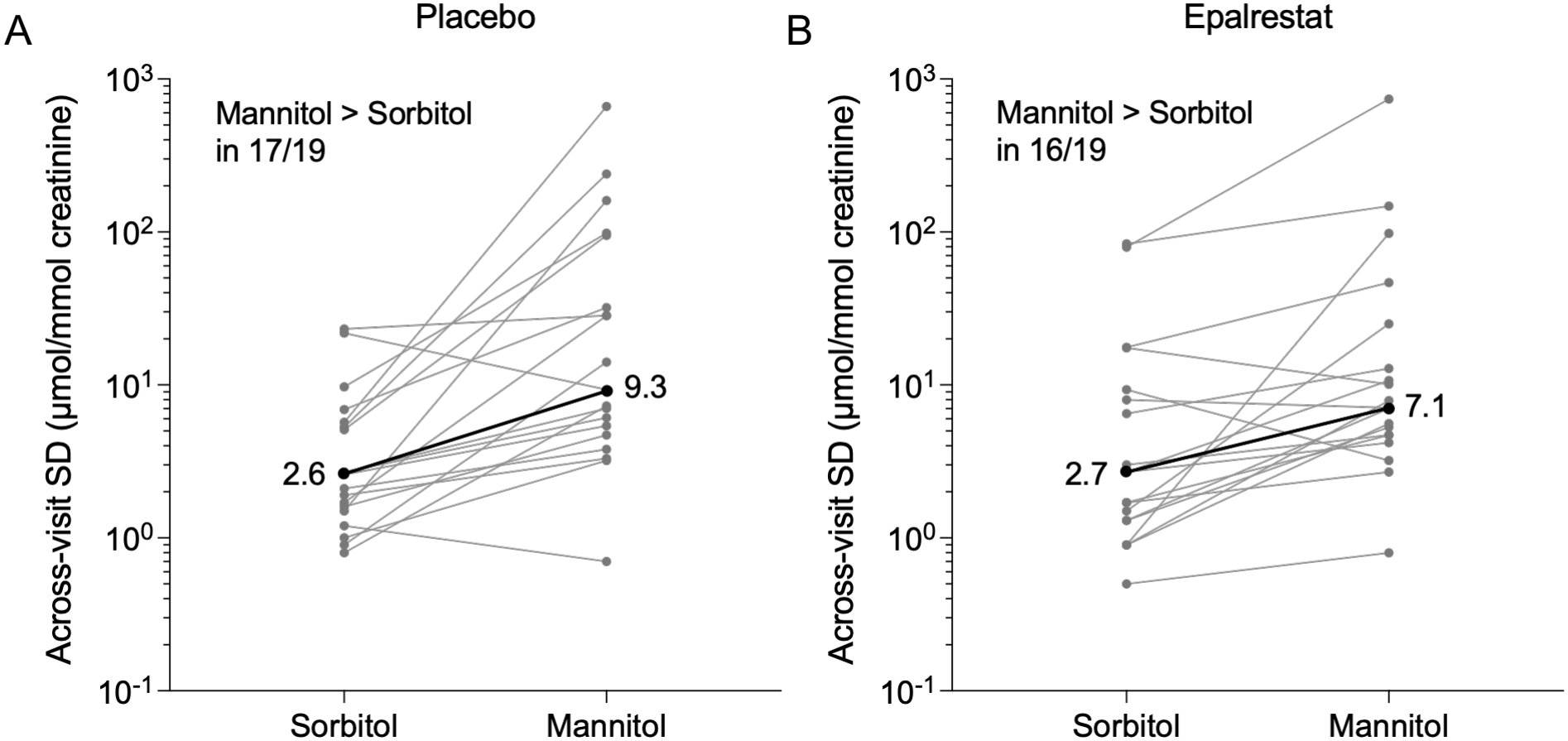
Across-visit standard deviation (SD) of urine sorbitol and mannitol measurements in the placebo group (A) and the epalrestat group (B). Gray, individual participants; black, median of across-visit SD of sorbitol and mannitol measurements. The y-axes are log scale.

**Supplementary Figure 2.**
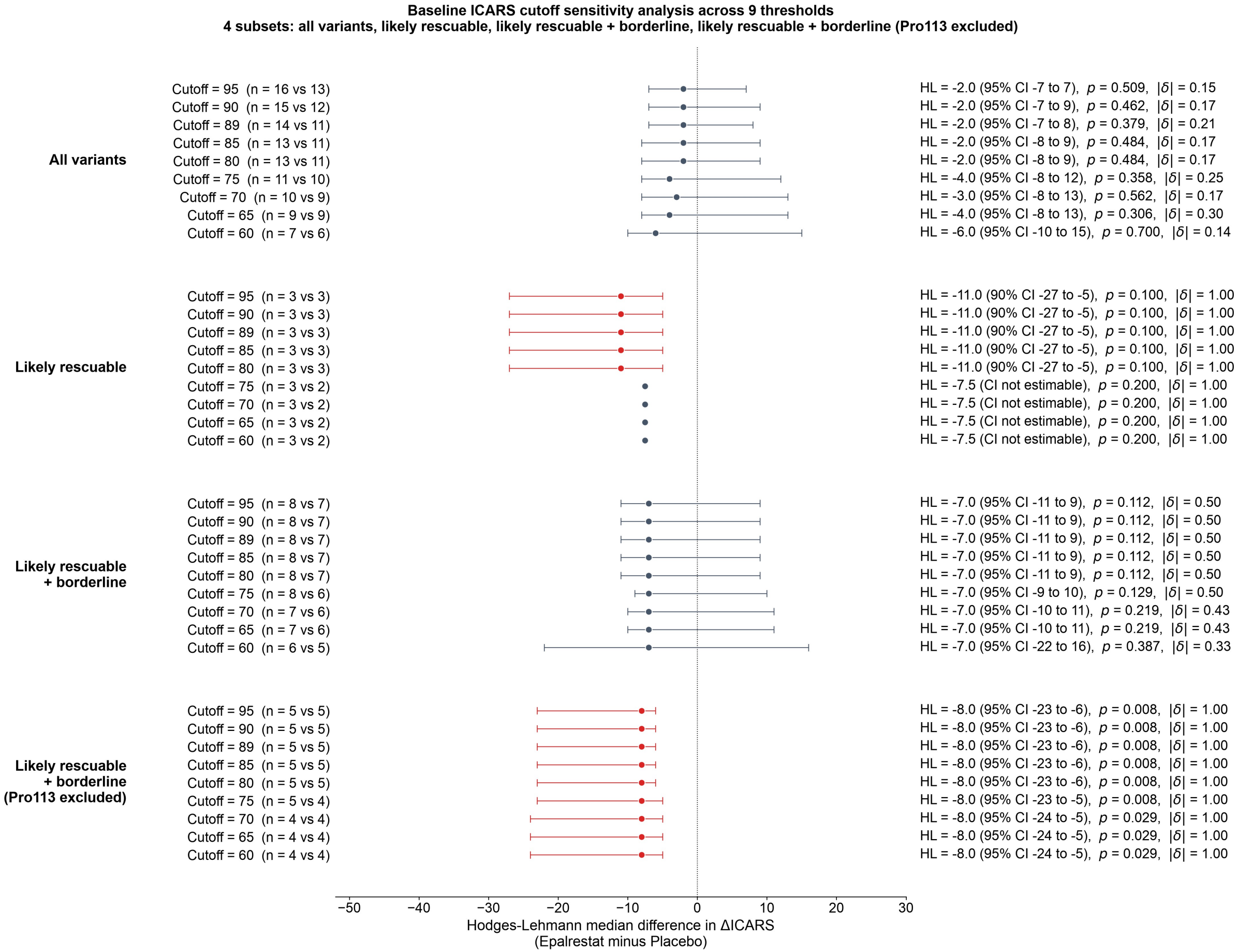
Baseline International Cooperative Ataxia Rating Scale (ICARS) total score cutoff sensitivity analysis across 9 thresholds (60-95) in 4 subsets (all variants; likely rescuable; likely rescuable + borderline; likely rescuable + borderline with Pro113 excluded). Hodges-Lehmann (HL) median difference in ΔICARS (epalrestat minus placebo), with 95% CI (90% or not estimable for likely rescuable subset). Red, CI excludes 0, gray: CI includes 0 or not estimable.

**Supplementary Figure 3.**
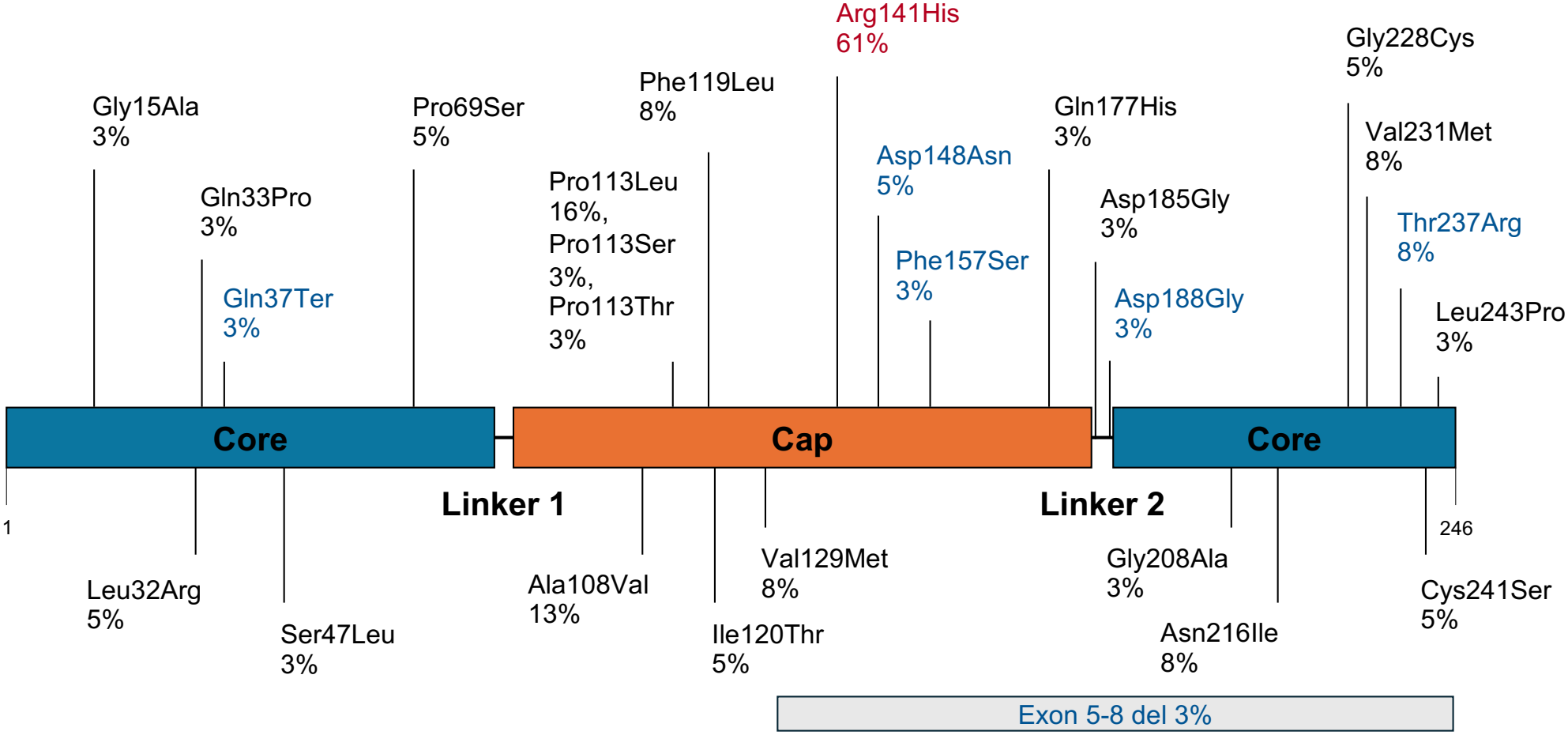
*PMM2* variants identified in the participants. 27 variants in total. The percentage indicates the proportion of participants with each variant (n = 38). Red text: Arg141His; blue text: severe loss-of-function (LOF) variants other than Arg141His. Human Genome Variation Society (HGVS) protein numbering follows NP_000294.1. Exon 5–8 del indicates the multiexon deletion: exons 5 through 8 [NC_000016.9:g.(8900265_8904935)_(8943195_?)del].

**Supplementary Figure 4.**
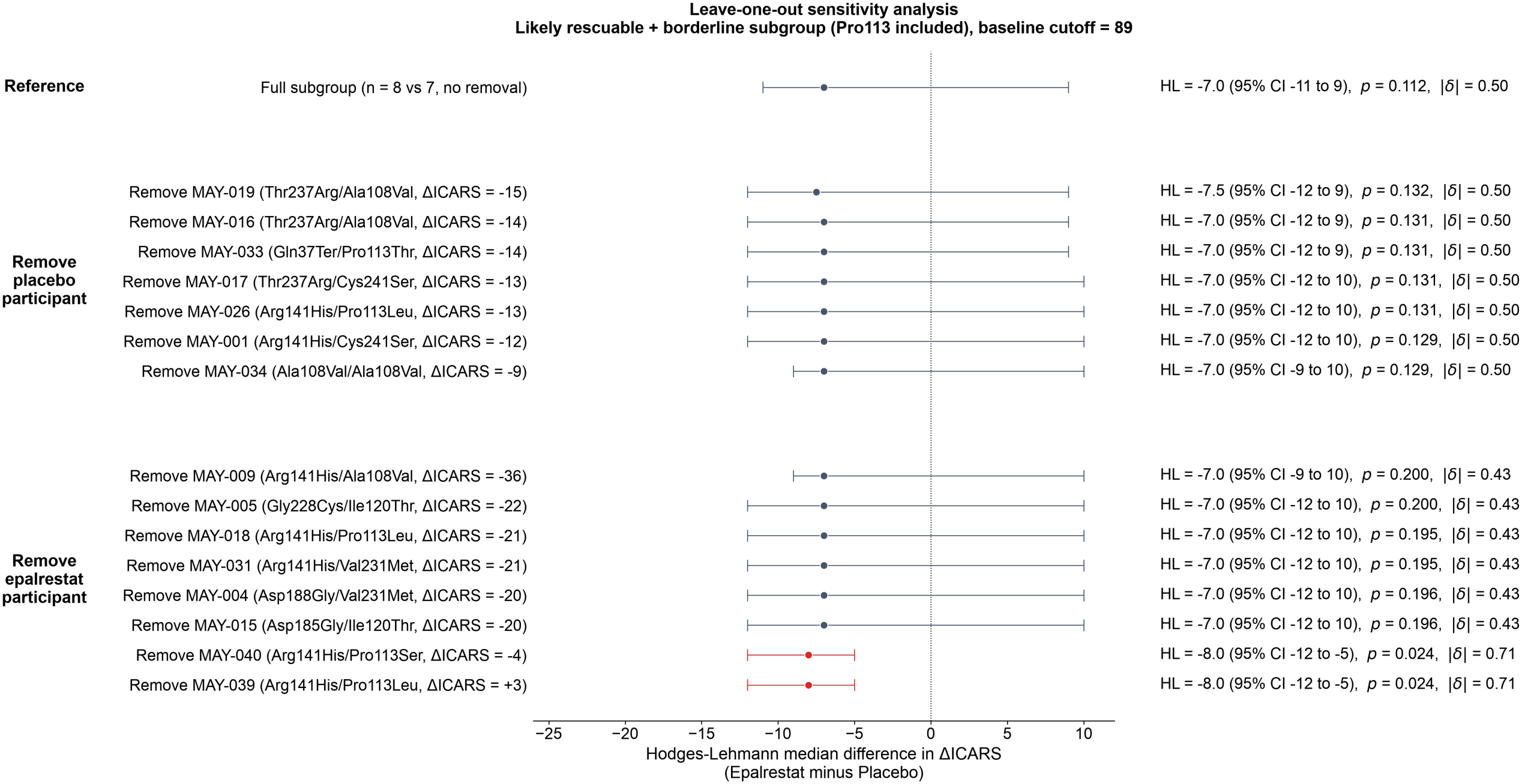
Leave-one-out sensitivity analysis in the subgroup of participants with at least one likely rescuable or borderline variant (Pro113 included), baseline cutoff = 89. The reference row is the full subgroup. Rows below, each row removes one participant. Hodges-Lehmann (HL) median difference in change in International Cooperative Ataxia Rating Scale (ΔICARS) (epalrestat minus placebo) with 95% CI. Red, the two participants (MAY-039, MAY-040) whose removal shifts the result to significant; gray: non-significant.

