## Supplementary Tables for "What did we learn from the first prospective, randomized, double-blind, placebo-controlled study of epalrestat therapy in pediatric participants with Phosphomannomutase 2 Deficiency (PMM2-CDG)?"

#### Supplementary Table 1. Participant disposition

| | **Placebo<br>n (%)** | **Epalrestat<br>n (%)** | **Overall<br>n (%)** |
| --- | --- | --- | --- |
| Number of Participants Screened (Screened Analysis Set[a]) | | | 42 |
| Number of Screen Failures[b] | | | 4 (9.5%) |
| Number of Participants Randomized[b] | 19 (100%) | 19 (100%) | 38 (90.5%) |
| Number of Participants Randomized, Not Treated[c] | 0 | 0 | 0 |
| Safety Analysis Set[c,d] | 19 (100%) | 19 (100%) | 38 (100%) |
| ITT Analysis Set[c,e] | 19 (100%) | 19 (100%) | 38 (100%) |
| mITT Analysis Set[c,f] | 19 (100%) | 19 (100%) | 38 (100%) |
| PK Analysis Set[c,g] | 0 | 19 (100%) | 19 (50.0%) |
| PP Analysis Set[c,h] | 14 (73.7%) | 13 (68.4%) | 27 (71.1%) |
| Completed Treatment Period[i] | | | |
| Yes | 0 | 0 | 0 |
| No | 19 (100%) | 19 (100%) | 38 (100%) |
| Completed Study[i] | | | |
| Yes | 0 | 0 | 0 |
| No | 19 (100%) | 19 (100%) | 38 (100%) |
| Reason for Study Discontinuation[i] | | | |
| Death | 0 | 1 (5.3%) | 1 (2.6%) |
| Lost to Follow-up | 0 | 4 (21.1%) | 4 (10.5%) |
| Sponsor Request | 19 (100%) | 13 (68.4%) | 32 (84.2%) |
| Withdrawal by Parent/Guardian | 0 | 1 (5.3%) | 1 (2.6%) |
| Reasons for Screen Failure[j,k] | | | |
| Inclusion Not Met/Exclusion Met | | | 4 (100%) |
| Exclusion 4 | | | 4 (100%) |

ITT = Intent-to-treat, mITT = modified Intent-to-treat, PK = Pharmacokinetic, PP = Per Protocol

[a]Screened Analysis Set consists of all participants who sign the informed consent form.

[b]The denominator for percentages is the Screened Analysis Set.

[c]The denominator for percentages is the number of randomized participants.

[d]Safety Analysis Set consists of all participants who receive any amount of study drug.

[e]ITT Analysis Set consists of all randomized participants who receive any amount of study drug.

[f]mITT Analysis Set consists of all randomized participants who receive any amount of study drug who have a post baseline value of urine sorbitol, ATIII, and ICARS total score (for participants ≥4 years old).

[g]Pharmacokinetic Analysis Set consists of all participants who receive at least one dose of epalrestat and have at least one PK sample post study drug administration.

[h]Per Protocol Analysis Set consists of all randomized participants who have completed the study without any major protocol deviations.

[i]The denominator for percentages is the ITT Analysis Set.

[j]The denominator for percentages is the number of screen failures.

[k]Participants who screen failed for more than one reason are counted once in each applicable row.

### Supplementary Table 2. Demographics (ITT analysis set)

| Characteristic | Placebo<br>(N=19) | Epalrestat<br>(N=19) | Overall<br>(N=38) |
| --- | --- | --- | --- |
| Age (years) | | | |
| n | 19 | 19 | 38 |
| Mean (SD) | 7.6 (4.19) | 8.5 (3.78) | 8.1 (3.96) |
| Median | 9.0 | 9.0 | 9.0 |
| Q1, Q3 | 4.0, 11.0 | 5.0, 12.0 | 5.0, 11.0 |
| Min, Max | 2, 15 | 2, 15 | 2, 15 |
| Subgroup, n (%) | n=19 | n=19 | n=38 |
| ≥2 to <12 years | 16 (84.2%) | 14 (73.7%) | 30 (78.9%) |
| ≥12 to <18 years | 3 (15.8%) | 5 (26.3%) | 8 (21.1%) |
| Sex, n (%) | n=19 | n=19 | n=38 |
| Female | 4 (21.1%) | 6 (31.6%) | 10 (26.3%) |
| Male | 15 (78.9%) | 13 (68.4%) | 28 (73.7%) |
| Race, n (%) | n=19 | n=19 | n=38 |
| White | 17 (89.5%) | 18 (94.7%) | 35 (92.1%) |
| Multiple | 1 (5.3%) | 1 (5.3%) | 2 (5.3%) |
| Native Hawaiian or Other Pacific Islander | 1 (5.3%) | 0 | 1 (2.6%) |
| Ethnicity, n (%) | n=19 | n=19 | n=38 |
| Hispanic or Latino | 3 (15.8%) | 4 (21.1%) | 7 (18.4%) |
| Not Hispanic or Latino | 16 (84.2%) | 15 (78.9%) | 31 (81.6%) |

Abbreviations: ITT = Intent-to-treat, SD = standard deviation, Q1 = 25th percentile (first quartile), Q3 = 75th percentile (third quartile)
Note: Percentages are based on the number of participants with non-missing data in the ITT Analysis Set in each column.

### Supplementary Table 3. Baseline participant characteristics (ITT analysis set)

| Characteristic | Placebo (N=19) | Epalrestat (N=19) | Overall (N=38) |
| --- | --- | --- | --- |
| Baseline Weight (kg) | | | |
| n | 19 | 19 | 38 |
| Mean (SD) | 27.57 (16.540) | 27.34 (13.576) | 27.45 (14.925) |
| Median | 19.70 | 24.45 | 22.58 |
| Q1, Q3 | 15.20, 37.65 | 15.60, 42.85 | 15.60, 39.60 |
| Min, Max | 9.4, 69.8 | 7.7, 49.5 | 7.7, 69.8 |
| Baseline Height (cm) | | | |
| n | 18 | 19 | 37 |
| Mean (SD) | 120.78 (26.543) | 121.57 (22.014) | 121.19 (23.982) |
| Median | 114.40 | 121.00 | 120.40 |
| Q1, Q3 | 100.00, 142.80 | 106.50, 139.20 | 101.60, 139.20 |
| Min, Max | 77.0, 173.0 | 79.0, 159.0 | 77.0, 173.0 |
| Baseline Body Mass Index ($kg/m^2$) | | | |
| n | 18 | 19 | 37 |
| Mean (SD) | 17.91 (3.533) | 17.09 (3.687) | 17.49 (3.587) |
| Median | 17.14 | 15.80 | 17.00 |
| Q1, Q3 | 15.80, 18.70 | 14.14, 20.28 | 15.06, 19.56 |
| Min, Max | 14.0, 29.3 | 10.5, 23.0 | 10.5, 29.3 |
| Baseline Body Mass Index (percentile) | | | |
| n | 18 | 19 | 37 |
| Mean (SD) | 53.2 (33.13) | 46.3 (34.41) | 49.6 (33.51) |
| Median | 49.0 | 45.0 | 46.0 |
| Q1, Q3 | 20.0, 87.0 | 9.0, 84.0 | 20.0, 85.0 |
| Min, Max | 8, 98 | 1, 99 | 1, 99 |
| Age at Presentation of PMM2-CDG Symptoms (years) | | | |
| n | 17 | 16 | 33 |
| Mean (SD) | 0.36 (0.356) | 0.31 (0.254) | 0.34 (0.307) |
| Median | 0.25 | 0.25 | 0.25 |
| Q1, Q3 | 0.17, 0.50 | 0.13, 0.46 | 0.17, 0.50 |
| Min, Max | 0.1, 1.6 | 0.1, 1.0 | 0.1, 1.6 |
| Age at PMM2-CDG Diagnosis (years) | | | |
| n | 19 | 19 | 38 |
| Mean (SD) | 1.66 (1.373) | 2.28 (3.830) | 1.97 (2.855) |
| Median | 1.08 | 0.67 | 1.00 |
| Q1, Q3 | 1.00, 1.95 | 0.50, 1.69 | 0.58, 1.75 |
| Min, Max | 0.0, 5.6 | 0.3, 14.4 | 0.0, 14.4 |
| Basis of Clinical Diagnosis, n (%) | n=19 | n=19 | n=38 |
| Developmental Delay | 14 (73.7%) | 15 (78.9%) | 29 (76.3%) |
| Hypotonia | 14 (73.7%) | 12 (63.2%) | 26 (68.4%) |
| Ataxia | 6 (31.6%) | 8 (42.1%) | 14 (36.8%) |
| Other | 8 (42.1%) | 6 (31.6%) | 14 (36.8%) |
| Cerebellar Abnormality On MRI | 6 (31.6%) | 6 (31.6%) | 12 (31.6%) |
| FTT | 6 (31.6%) | 6 (31.6%) | 12 (31.6%) |
| Feeding Difficulties | 6 (31.6%) | 6 (31.6%) | 12 (31.6%) |
| Seizure | 4 (21.1%) | 4 (21.1%) | 8 (21.1%) |
| Inverted Nipples | 0 | 2 (10.5%) | 2 (5.3%) |

| Characteristic | Placebo<br>(N=19) | Epalrestat<br>(N=19) | Overall<br>(N=38) |
| --- | --- | --- | --- |
| Pericardial Fluid | 0 | 2 (10.5%) | 2 (5.3%) |
| Abnormal Fat Pads | 0 | 1 (5.3%) | 1 (2.6%) |
| Baseline ICARS Total Score | | | |
| n | 16 | 18 | 34 |
| Mean (SD) | 64.8 (24.77) | 66.5 (20.90) | 65.7 (22.46) |
| Median | 63.0 | 64.5 | 63.5 |
| Q1, Q3 | 42.0, 90.5 | 53.0, 88.0 | 45.0, 89.0 |
| Min, Max | 18, 97 | 33, 97 | 18, 97 |
| Baseline NPCRS Total Score | | | |
| n | 19 | 19 | 38 |
| Mean (SD) | 20.1 (7.44) | 21.9 (7.18) | 21.0 (7.27) |
| Median | 18.0 | 23.0 | 21.5 |
| Q1, Q3 | 14.0, 25.0 | 16.0, 27.0 | 15.0, 26.0 |
| Min, Max | 10, 37 | 11, 34 | 10, 37 |
| Baseline Urine Sorbitol (μmol/mmol of creatinine) | | | |
| n | 19 | 19 | 38 |
| Mean (SD) | 10.6 (7.18) | 17.7 (27.87) | 14.1 (20.40) |
| Median | 8.0 | 9.0 | 9.0 |
| Q1, Q3 | 5.0, 13.0 | 7.0, 15.0 | 6.0, 14.0 |
| Min, Max | 5, 35 | 1, 126 | 1, 126 |
| Baseline Urine Mannitol (μmol/mmol of creatinine) | | | |
| n | 19 | 19 | 38 |
| Mean (SD) | 73.1 (187.98) | 70.6 (217.26) | 71.8 (200.39) |
| Median | 22.0 | 20.0 | 20.5 |
| Q1, Q3 | 12.0, 40.0 | 16.0, 22.0 | 13.0, 37.0 |
| Min, Max | 9, 841 | 6, 967 | 6, 967 |
| Baseline ATIII (%) | | | |
| n | 19 | 19 | 38 |
| Mean (SD) | 66.9 (21.77) | 58.6 (22.03) | 62.8 (22.02) |
| Median | 66.0 | 57.0 | 61.0 |
| Q1, Q3 | 49.0, 83.0 | 48.0, 71.0 | 49.0, 76.0 |
| Min, Max | 34, 116 | 22, 108 | 22, 116 |
| Baseline ALT (U/L) | | | |
| n | 19 | 19 | 38 |
| Mean (SD) | 51.9 (45.20) | 45.4 (30.98) | 48.7 (38.36) |
| Median | 37.0 | 31.0 | 35.0 |
| Q1, Q3 | 21.0, 69.0 | 26.0, 49.0 | 22.0, 55.0 |
| Min, Max | 13, 172 | 18, 127 | 13, 172 |
| Baseline ALT Category (U/L), n (%) | n=19 | n=19 | n=38 |
| >ULN | 5 (26.3%) | 5 (26.3%) | 10 (26.3%) |
| ≤ULN | 14 (73.7%) | 14 (73.7%) | 28 (73.7%) |
| Baseline AST (U/L) | | | |
| n | 19 | 19 | 38 |
| Mean (SD) | 45.4 (22.17) | 36.8 (11.43) | 41.1 (17.93) |
| Median | 42.0 | 34.0 | 36.5 |
| Q1, Q3 | 31.0, 59.0 | 28.0, 42.0 | 29.0, 51.0 |
| Min, Max | 15, 99 | 22, 61 | 15, 99 |

| **Characteristic** | **Placebo<br>(N=19)** | **Epalrestat<br>(N=19)** | **Overall<br>(N=38)** |
| --- | --- | --- | --- |
| Baseline AST Category (U/L), n (%) | n=19 | n=19 | n=38 |
| >ULN | 5 (26.3%) | 2 (10.5%) | 7 (18.4%) |
| ≤ULN | 14 (73.7%) | 17 (89.5%) | 31 (81.6%) |

Abbreviations: ALP = alkaline phosphatase, ALT = alanine aminotransferase, AST = aspartate aminotransferase, ATIII = antithrombin activity, FTT = failure to thrive, ICARS = international cooperative ataxia rating scale, ITT = Intent-to-treat, LLN = lower limit of normal, MRI = magnetic resonance imaging, NPCRS = Nijmegen pediatric CDG rating scale, Q1 = 25th percentile (first quartile), Q3 = 75th percentile (third quartile), SD = standard deviation, ULN = upper limit of normal

Note: Percentages are based on the number of participants with non-missing data in the ITT Analysis Set in each column.

### Supplementary Table 4. Primary efficacy endpoint – multi-component rank-sum test involving ATIII, urine sorbitol, ICARS total score (mITT analysis set)

| **Parameter** | **Visit**<br>**Statistic** | |
| --- | --- | --- |
| ATIII, Urine Sorbitol (ULN), ICARS Total Score Multi-Component Rank-Sum | Rank-Sum of Change from Baseline to DB Month 15[a] | |
| | Epalrestat n, Placebo n | En=18, Pn=16 |
| | $p$-value[b] | 0.626 |
| | Median Difference (SE)[c] | -4.00 (7.015) |
| | 95% CI for Difference[c] | (-16.50, 11.00) |

Abbreviations: CI = confidence interval, DB = double-blind, mITT = modified intent-to-treat, Q1 = 25th percentile (first quartile), Q3 = 75th percentile (third quartile), SE = standard error.

Note: The baseline value for double-blind analyses is defined as the last non-missing evaluation prior to the first administration of study drug (epalrestat or placebo).

[a]For participants missing Month 15 values, a last observation carried forward (LOCF) imputation was used.

[b]$P$-value ($\alpha = 0.05$) is based on Monte Carlo estimation of exact $p$-values from the Wilcoxon Rank-Sum test.

[c]The median differences, standard errors (SE) and associated CIs of the median differences between treatment groups are constructed using the Hodges-Lehmann estimate.

#### Supplementary Table 5. Supplemental rank-sum test statistical analysis of the primary efficacy endpoint (mITT Analysis set)

| Parameter | Visit<br>Statistic | |
| --- | --- | --- |
| ATIII, Urine Sorbitol (ULN), ICARS Total Score (with Imputation) Multi-Component Rank-Sum | Rank-Sum of Change from Baseline to DB Month 15[a] | |
| | Epalrestat n, Placebo n | En=19, Pn=19 |
| | *p*-value[b] | 0.444 |
| | Median Difference (SE)[c] | -5.00 (6.760) |
| | 95% CI for Difference[c] | (-19.00, 7.50) |

Abbreviations: CI = confidence interval, DB = double-blind, mITT = modified intent-to-treat, Q1 = 25th percentile (first quartile), Q3 = 75th percentile (third quartile), SE = standard error.

Note: The baseline value for double-blind analyses is defined as the last non-missing evaluation prior to the first administration of study drug (epalrestat or placebo).

[a]For participants missing Month 15 values, a last observation carried forward (LOCF) imputation was used.

[b]*P*-value ($\alpha = 0.05$) is based on Monte Carlo estimation of exact *p*-values from the Wilcoxon Rank-Sum test.

[c]The median differences, standard errors (SE) and associated CIs of the median differences between treatment groups are constructed using the Hodges-Lehmann estimate.

### Supplementary Table 6. Secondary endpoints rank-sum test (ITT analysis set)

| **Parameter** | **Visit**<br>**Statistic** | |
| --- | --- | --- |
| Urine Polyols (ULN)<br>Multi-Component Rank-Sum | Rank-Sum of Change from Baseline to DB Month 15[a] | |
| | Epalrestat n, Placebo n | En=19, Pn=19 |
| | *p*-value[b] | 0.705 |
| | Median Difference (SE)[c] | 2.50 (6.505) |
| | 95% CI for Difference[c] | (-11.00, 14.50) |
| ICARS, NPCRS<br>Multi-Component Rank-Sum | Rank-Sum of Change from Baseline to DB Month 15[a] | |
| | Epalrestat n, Placebo n | En=18, Pn=16 |
| | *p*-value[b] | 0.130 |
| | Median Difference (SE)[c] | 7.75 (5.102) |
| | 95% CI for Difference[c] | (-2.50, 17.50) |
| Liver Transaminases (ULN)<br>Multi-Component Rank-Sum | Rank-Sum of Change from Baseline to DB Month 15 [a] | |
| | Epalrestat n, Placebo n | En=19, Pn=19 |
| | *p*-value[b] | 0.505 |
| | Median Difference (SE) [c] | 5.00 (10.332) |
| | 95% CI for Difference[c] | (-14.50, 26.00) |
| Transferrin mono-oligo/di-oligo Ratio | Rank-Sum of Change from Baseline to DB Month 15 [a] | |
| | Epalrestat n, Placebo n | En=19, Pn=19 |
| | *p*-value[b] | 0.917 |
| | Median Difference (SE) [c] | 1.00 (4.209) |
| | 95% CI for Difference[c] | (-7.50, 9.00) |
| Transferrin A-oligo/di-oligo Ratio | Rank-Sum of Change from Baseline to DB Month 15 [a] | |
| | Epalrestat n, Placebo n | En=19, Pn=19 |
| | *p*-value[b] | 0.983 |
| | Median Difference (SE) [c] | 1.00 (4.209) |
| | 95% CI for Difference[c] | (-8.00, 8.50) |
| BMI-for-Age Percentile (%) | Rank-Sum of Change from Baseline to DB Month 15 [a] | |
| | Epalrestat n, Placebo n | En=19, Pn=18 |
| | *p*-value[b] | 0.211 |
| | Median Difference (SE) [c] | 4.75 (3.954) |
| | 95% CI for Difference[c] | (-3.00, 12.50) |

Abbreviations: CI = confidence interval, DB = double-blind, ITT = Intent-to-treat, Q1 = 25th percentile (first quartile), Q3 = 75th percentile (third quartile), SE = standard error.

Note: The baseline value for double-blind analyses is defined as the last non-missing evaluation prior to the first administration of study drug (epalrestat or placebo).

[a]For participants missing Month 15 values, a last observation carried forward (LOCF) imputation was used.

[b]*P*-value ($\alpha = 0.05$) is based on Monte Carlo estimation of exact *p*-values from the Wilcoxon Rank-Sum test.

[c]The median differences, standard errors, and associated CIs of the median differences between treatment groups are constructed using the Hodges-Lehmann estimate.

#### Supplementary Table 7. *PMM2* genotypes and ICARS total scores

| Treatment | Participant ID | Variant 1 | Variant 2 | Baseline | Month 12 | ΔICARS |
|---|---|---|---|---|---|---|
| Placebo (n = 19) | MAY-001 | p.Arg141His | p.Cys241Ser | 43 | 31 | -12 |
| | MAY-006 | p.Arg141His | p.Phe119Leu | 92 | 91 | -1 |
| | MAY-007 | p.Arg141His | p.Val129Met | 97 | 99 | 2 |
| | MAY-011 | p.Arg141His | p.Asn216Ile | 89 | 89 | 0 |
| | MAY-013 | p.Arg141His | p.Asn216Ile | 63 | 47 | -16 |
| | MAY-016 | p.Thr237Arg | p.Ala108Val | 49 | 35 | -14 |
| | MAY-017 | p.Thr237Arg | p.Cys241Ser | 39 | 26 | -13 |
| | MAY-019 | p.Thr237Arg | p.Ala108Val | 41 | 26 | -15 |
| | MAY-021 | p.Arg141His | p.Gly15Ala | 95 | 96 | 1 |
| | MAY-024 | p.Asp148Asn | p.Pro113Leu | 96 | 94 | -2 |
| | MAY-026 | p.Arg141His | p.Pro113Leu | 40 | 27 | -13 |
| | MAY-028 | p.Arg141His | p.Pro113Leu | N/A (aged <4) | | |
| | MAY-030 | p.Arg141His | p.Leu32Arg | N/A (aged <4) | | |
| | MAY-032 | p.Arg141His | p.Leu32Arg | 18 | 6 | -12 |
| | MAY-033 | p.Gln37Ter | p.Pro113Thr | 63 | 49 | -14 |
| | MAY-034 | p.Ala108Val | p.Ala108Val | 79 | 70 | -9 |
| | MAY-035 | p.Asp148Asn | p.Pro69Ser | 71 | 60 | -11 |
| | MAY-037 | p.Phe157Ser | p.Gln177His | 63 | 44 | -19 |
| | MAY-041 | p.Ala108Val | p.Leu243Pro | N/A (aged <4) | | |
| Epalrestat (n = 19) | MAY-004 | p.Asp188Gly | p.Val231Met | 53 | 33 | -20 |
| | MAY-005 | p.Gly228Cys | p.Ile120Thr | 40 | 18 | -22 |
| | MAY-008 | p.Arg141His | p.Gly208Ala | 88 | 72 | -16 |
| | MAY-009 | p.Arg141His | p.Ala108Val | 53 | 17 | -36 |
| | MAY-010 | p.Arg141His | p.Val231Met | 95 | 93 | -2 |
| | MAY-012 | p.Arg141His | p.Asn216Ile | 60 | 44 | -16 |
| | MAY-014 | p.Arg141His | p.Val129Met | 89 | 94 | 5 |
| | MAY-015 | p.Asp185Gly | p.Ile120Thr | 36 | 16 | -20 |
| | MAY-018 | p.Arg141His | p.Pro113Leu | 64 | 43 | -21 |
| | MAY-020 | p.Arg141His | p.Phe119Leu | 97 | 94 | -3 |
| | MAY-022 | c.del(exon 5–8) | p.Pro113Leu | 92 | 86 | -6 |
| | MAY-023 | p.Ser47Leu | p.Gln33Pro | 65 | 63 | -2 |
| | MAY-025 | p.Arg141His | p.Phe119Leu | N/A (aged <4) | | |
| | MAY-029 | p.Arg141His | p.Val129Met | 79 | 68 | -11 |
| | MAY-031 | p.Arg141His | p.Val231Met | 72 | 51 | -21 |
| | MAY-036 | p.Pro69Ser | p.Pro69Ser | 79 | 65 | -14 |
| | MAY-039 | p.Arg141His | p.Pro113Leu | 45 | 48 | 3 |
| | MAY-040 | p.Arg141His | p.Pro113Ser | 33 | 29 | -4 |
| | MAY-042 | p.Arg141His | p.Gly228Cys | 57 | 58 | 1 |

Human Genome Variation Society (HGVS) protein numbering follows NP_000294.1. c.del(exon 5–8) indicates the multiexon deletion: exons 5 through 8 [NC_000016.9:g.(8900265_8904935)_(8943195_?)del].

### Supplementary Table 8. Clinical characteristics and ICARS outcomes in participants with baseline ICARS total score ≥89

| Treatment | Participant ID | Baseline | Month 12 | ΔICARS | Clinical note |
|---|---|---|---|---|---|
| Placebo | MAY-007 | 97 | 99 | 2 | Autistic, severe ID, no speech |
| | MAY-024 | 96 | 94 | -2 | Autistic, severe ID, no speech |
| | MAY-021 | 95 | 96 | 1 | Autistic, severe ID, no speech |
| | MAY-006 | 92 | 91 | -1 | Autistic, severe ID, no speech |
| | MAY-011 | 89 | 89 | 0 | Autistic, severe ID, no speech, reacts to words and stimuli |
| Epalrestat | MAY-020 | 97 | 94 | -3 | Autistic, severe ID, no speech |
| | MAY-010 | 95 | 93 | -2 | Autistic, severe ID, no speech |
| | MAY-022 | 92 | 86 | -6 | Autistic, severe ID, no speech |
| | MAY-014 | 89 | 94 | 5 | Autistic, severe ID, no speech, reacts to words and stimuli |

The listed participants were the only participants in the cohort who were nonverbal and autistic with severe intellectual disability (ID).

### Supplementary Table 9. Double-blind drug exposure and treatment compliance (Safety Analysis Set)

| | **Placebo<br>(N=19)** | **Epalrestat<br>(N=19)** |
|---|---|---|
| Total Duration of Exposure (days) | | |
| n | 19 | 19 |
| Mean (SD) | 453.1 (39.76) | 406.3 (84.71) |
| Median | 459.0 | 451.0 |
| Q1, Q3 | 442.0, 472.0 | 284.0, 461.0 |
| Min, Max | 330, 543 | 261, 481 |
| Total Duration of Exposure (months) | | |
| n | 19 | 19 |
| Mean (SD) | 14.89 (1.306) | 13.35 (2.783) |
| Median | 15.08 | 14.82 |
| Q1, Q3 | 14.52, 15.51 | 9.33, 15.15 |
| Min, Max | 10.8, 17.8 | 8.6, 15.8 |
| Subgroup, n (%) | | |
| ≥ 1 day | 19 (100%) | 19 (100%) |
| ≥ 1 month | 19 (100%) | 19 (100%) |
| ≥ 3 months | 19 (100%) | 19 (100%) |
| ≥ 6 months | 19 (100%) | 19 (100%) |
| ≥ 9 months | 19 (100%) | 16 (84.2%) |
| ≥ 12 months | 18 (94.7%) | 14 (73.7%) |
| Overall Compliance (%) | | |
| n | 19 | 19 |
| Mean (SD) | 89.560 (15.871) | 87.127 (17.619) |
| Median | 93.882 | 93.969 |
| Q1, Q3 | 85.200, 99.556 | 86.090, 97.910 |
| Min, Max | 33.44, 100.79 | 33.07, 100.05 |
| <80% | 3 (15.8%) | 4 (21.1%) |
| 80% to ≤100% | 13 (68.4%) | 14 (73.7%) |
| >100% | 3 (15.8%) | 1 (5.3%) |

Abbreviations: Q1 = 25th percentile (first quartile), Q3 = 75th percentile (third quartile), SD = standard deviation.

Notes: Total duration of exposure in days is calculated as the date of last dose - date of first dose +1. Total duration of exposure in months is calculated as the total duration of exposure in days/30.4375. Compliance > 100% are due to the compliance calculation; per the completed daily study drug diaries, none of the participants took more than 3 doses per day.

### Supplementary Table 10. Overall summary of TEAEs during the double-blind phase (Safety analysis set)

| | Placebo (N=19) | | Epalrestat (N=19) | | Overall (N=38) | |
|---|---|---|---|---|---|---|
| **TEAE Category** | **n (%)** | **[E]** | **n (%)** | **[E]** | **n (%)** | **[E]** |
| Any TEAE | 19 (100%) | 201 | 19 (100%) | 208 | 38 (100%) | 409 |
| TEAE by Maximum Severity | | | | | | |
| Grade 1 | 4 (21.1%) | 162 | 4 (21.1%) | 145 | 8 (21.1%) | 307 |
| Grade 2 | 10 (52.6%) | 32 | 8 (42.1%) | 39 | 18 (47.4%) | 71 |
| Grade 3 | 3 (15.8%) | 5 | 4 (21.1%) | 17 | 7 (18.4%) | 22 |
| Grade 4 | 2 (10.5%) | 2 | 3 (15.8%) | 7 | 5 (13.2%) | 9 |
| Grade 5 | 0 | 0 | 0 | 0 | 0 | 0 |
| TEAE by Closest Relationship to Study Drug | | | | | | |
| Definitely Related | 1 (5.3) | 1 | 3 (15.8%) | 4 | 4 (10.5%) | 5 |
| Probably Related | 2 (10.5%) | 2 | 11 (57.9%) | 11 | 13 (34.2%) | 13 |
| Possibly Related | 13 (68.4%) | 39 | 2 (10.5%) | 35 | 15 (39.5%) | 74 |
| Unlikely Related | 2 (10.5%) | 55 | 3 (15.8%) | 56 | 5 (13.2%) | 111 |
| Not Related | 1 (5.3%) | 104 | 0 | 102 | 1 (2.6%) | 206 |
| Serious TEAE | 4 (21.1%) | 6 | 8 (42.1%) | 25 | 12 (31.6%) | 31 |
| TEAE Leading to Death | 0 | 0 | 0 | 0 | 0 | 0 |
| Treatment-Related TEAE | 16 (84.2%) | 42 | 16 (84.2%) | 50 | 32 (84.2%) | 92 |
| Treatment-Related Grade 3 or higher TEAE | 1 (5.3%) | 1 | 0 | 0 | 1 (2.6%) | 1 |
| Treatment-Related Serious TEAE | 0 | 0 | 0 | 0 | 0 | 0 |
| TEAE Leading to Study Drug Discontinuation | 0 | 0 | 0 | 0 | 0 | 0 |

E = number of events, TEAE = treatment-emergent adverse event.
Note: Participants are counted in the highest TEAE severity they experience and in the closest relationship to study drug category. Percentages are based on the number of participants in the Safety Analysis Set in each column.

### Supplementary Table 11. Overall summary of TEAEs during the open-label extension phase (Safety Analysis Set)

| | Epalrestat<br>(N=28) | |
|---|---|---|
| TEAE Category | n (%) | [E] |
| Any TEAE | 18 (64.3%) | 38 |
| TEAE by Maximum Severity | | |
| Grade 1 | 14 (50.0%) | 32 |
| Grade 2 | 1 (3.6%) | 2 |
| Grade 3 | 2 (7.1%) | 2 |
| Grade 4 | 0 | 1 |
| Grade 5 | 1 (3.6%) | 1 |
| TEAE by Closest Relationship to Study Drug | | |
| Definitely Related | 8 (28.6%) | 8 |
| Probably Related | 0 | 3 |
| Possibly Related | 5 (17.9%) | 10 |
| Unlikely Related | 2 (7.1%) | 3 |
| Not Related | 3 (10.7%) | 14 |
| Serious TEAE | 3 (10.7%) | 4 |
| TEAE Leading to Death | 1 (3.6%) | 1 |
| Treatment-Related TEAE | 13 (46.4%) | 21 |
| Treatment-Related Grade 3 or higher TEAE | 0 | 0 |
| Treatment-Related Serious TEAE | 0 | 0 |
| TEAE Leading to Study Drug Discontinuation | 0 | 0 |

Abbreviation: AE = adverse event, E = number of events, TEAE = treatment-emergent adverse event.
Note: Participants are counted in the highest TEAE severity they experience and in the closest relationship to study drug category. Percentages are based on the number of participants in the Safety Analysis Set in each column.

#### Supplementary Table 12. Descriptive statistics and Spearman correlations between biochemical markers and liver stiffness (FibroScan)

| Variable | N | Median (IQR) | Spearman $\rho$ | $p$-value | FDR-adjusted $p$ |
| --- | --- | --- | --- | --- | --- |
| ALT (U/L) | 41 | 37.0 (41.0) | 0.53 | 0.0004 | 0.002 |
| AST (U/L) | 41 | 40.0 (21.0) | 0.37 | 0.017 | 0.028 |
| Factor XI (%) | 41 | 60.0 (18.0) | −0.40 | 0.010 | 0.025 |
| Antithrombin III (%) | 41 | 66.0 (33.0) | −0.34 | 0.031 | 0.039 |
| Albumin (g/dL) | 41 | 4.3 (0.5) | 0.14 | 0.382 | 0.382 |

Values shown are median (IQR) for each biochemical marker. Spearman’s rank correlation coefficient ($\rho$) was computed between each marker and liver stiffness. $p$-values were adjusted for multiple comparisons using the Benjamini–Hochberg false discovery rate (FDR) procedure. Bold indicates FDR-adjusted $p < 0.05$. ALT, alanine aminotransferase; AST, aspartate aminotransferase; IQR, interquartile range.

#### Supplementary Table 13. Biochemical marker levels stratified by FibroScan severity group

| Variable | No significant fibrosis (LSM ≤ 7 kPa), n = 38 | Intermediate fibrosis (7 < LSM ≤ 12 kPa), n = 3 | U | $p$ |
| --- | --- | --- | --- | --- |
| ALT (U/L) | 35 (31.5) | 63 (16) | 24 | 0.104 |
| AST (U/L) | 36.5 (21.5) | 58 (13) | 20 | 0.067 |
| Factor XI (%) | 61 (23.2) | 42 (8.5) | 100 | 0.033 |
| Antithrombin III (%) | 66 (32.5) | 46 (17) | 72 | 0.468 |
| Albumin (g/dL) | 4.3 (0.5) | 4.2 (0.2) | 78 | 0.313 |

Values are median (IQR). Participants were categorized according to liver stiffness measurement (LSM) thresholds provided by the FibroScan operator: no significant fibrosis (LSM ≤ 7 kPa, F0–F1) and intermediate fibrosis (7 < LSM ≤ 12 kPa, F2–F3). No participants had LSM > 12 kPa. Between-group differences were assessed using the Mann-Whitney U test (two-tailed). Results should be interpreted with caution given the small number of participants with LSM > 7 kPa (n = 3). ALT, alanine aminotransferase; AST, aspartate aminotransferase; IQR, interquartile range; LSM, liver stiffness measurement.

### Supplementary Table 14. Structure-based amenability stratification of the 27 *PMM2* variants identified in the trial cohort

| | HGVS nucleotide | HGVS protein |
| --- | --- | --- |
| Severe-LOF alleles<br>(7) | c.109C>T | p.Gln37Ter |
| | c.422G>A | p.Arg141His |
| | c.442G>A | p.Asp148Asn |
| | c.470T>C | p.Phe157Ser |
| | c.563A>G | p.Asp188Gly |
| | c.710C>G | p.Thr237Arg |
| | c.(347+1_348-1)_(*1513_?)del | p.0 |
| **Amenability** | **HGVS nucleotide** | **HGVS Protein** |
| Likely rescuable<br>(2) | c.323C>T | p.Ala108Val |
| | c.359T>C | p.Ile120Thr |
| Borderline<br>(6) | c.554A>G | p.Asp185Gly |
| | c.338C>T | p.Pro113Leu |
| | c.337C>T | p.Pro113Ser |
| | c.337C>A | p.Pro113Thr |
| | c.691G>A | p.Val231Met |
| | c.722G>C | p.Cys241Ser |
| Likely non-rescuable<br>(12) | c.44G>C | p.Gly15Ala |
| | c.95T>G | p.Leu32Arg |
| | c.98A>C | p.Gln33Pro |
| | c.140C>T | p.Ser47Leu |
| | c.205C>T | p.Pro69Ser |
| | c.357C>A | p.Phe119Leu |
| | c.385G>A | p.Val129Met |
| | c.531G>C | p.Gln177His |
| | c.623G>C | p.Gly208Ala |
| | c.647A>T | p.Asn216Ile |
| | c.682G>T | p.Gly228Cys |
| | c.728T>C | p.Leu243Pro |

HGVS = Human Genome Variation Society

Nucleotide numbering follows NM_000303.3. Protein numbering follows NP_000294.1. A presumed nomenclature of c.(347+1_348-1)_(*1513_?)del was used for the multiexon deletion: exons 5 through 8 [NC_000016.9:g.(8900265_8904935)_(8943195_?)del].

The structural analysis and the structural rationale are presented in Supplementary Tables 15 and 16.

### Supplementary Table 15. Structural measurements

| Amenability | Variant | Domain | d($Mg^{2+}$) | d(G16BP) | d(ChB) | ΔSASA | IF Res | Mg $H_2O$ | HB Part | Structural rationale |
|---|---|---|---|---|---|---|---|---|---|---|
| Likely rescuable | p.Ala108Val | Cap/interface | 38.9 | 23.4 | 31.5 | 66.6 | 2 | 0 | 1 | Backbone O→Asn101.ND2 H-bond preserved by any substitution; Ala→Val a minor +$CH_3$ the 67 $Å^2$ interface tolerates. |
| | p.Ile120Thr | Cap/interface | 30.3 | 15.6 | 30.8 | 38.3 | 2 | 0 | 1 | Conservative polar-for-hydrophobic at a 38 $Å^2$ interface; backbone O→Thr118.N H-bond kept, new OH solvent-satisfied. |
| Borderline | p.Asp185Gly | Linker-2 | 19.2 | 18.5 | 46.9 | 0.0 | 0 | 0 | 0 | Flexible linker-2 turn accommodates the change; adds a local penalty but does not break cap closure. |
| | p.Pro113Leu/Ser/Thr | Cap/interface | 37.2 | 20.8 | 33.7 | 17.8 | 1 | 0 | 0 | Shallowest interface footprint (18 $Å^2$); Leu112–Pro113 trans, α-helical φ/ψ accept any residue. |
| | p.Val231Met | Core C-terminal | 11.2 | 20.9 | 54.6 | 0.0 | 0 | 0 | 0 | Buried, highly dynamic C-terminal core (B 62); conservative Val→Met, added rotamer freedom likely absorbed. |
| | p.Cys241Ser | Core C-terminal | 14.7 | 22.6 | 60.3 | 0.0 | 0 | 0 | 0 | Isosteric but buried; Ser-OH carries a desolvation penalty unless it reaches a backbone carbonyl or water. |
| Likely non-rescuable | p.Gly15Ala | Core N-terminal | 11.7 | 15.2 | 48.0 | 0.0 | 0 | 0 | 0 | β1–α1 catalytic loop (4.4 Å from Mg); loss of Gly flexibility distorts active-site geometry. |
| | p.Leu32Arg | Core N-terminal | 13.4 | 20.2 | 53.2 | 0.0 | 0 | 0 | 0 | Buried charge in a hydrophobic core → steric/electrostatic frustration and degradation. |
| | p.Gln33Pro | Core N-terminal | 22.5 | 29.0 | 53.6 | 0.0 | 0 | 0 | 0 | Proline in a core helix — canonical helix-breaker. |
| | p.Ser47Leu | Core N-terminal | 16.2 | 10.1 | 39.2 | 0.0 | 0 | 0 | 0 | Active-site catalytic loop; loses hydroxyl H-bonding. |
| | p.Pro69Ser | Core N-terminal | 17.9 | 16.1 | 41.4 | 0.0 | 0 | 0 | 0 | Densely packed core; loses the rigidity required for catalytic packing. |
| | p.Phe119Leu | Cap/interface | 33.7 | 16.8 | 28.3 | 43.7 | 2 | 0 | 0 | Interface aromatic (44 $Å^2$); loses inter-subunit π-stacking with no H-bond to compensate. |
| | p.Val129Met | Cap | 27.1 | 12.6 | 33.9 | 0.0 | 0 | 0 | 0 | Buried cap core neighboring G16BP-binding Asn128. |

| Amenability | Variant | Domain | d($Mg^{2+}$) | d(G16BP) | d(ChB) | ΔSASA | IF Res | Mg $H_2O$ | HB Part | Structural rationale |
|---|---|---|---|---|---|---|---|---|---|---|
| | p.Gln177His | Cap | 16.6 | 4.0 | 39.9 | 0.0 | 0 | 0 | 0 | G16BP-pocket-adjacent (4.0 Å) plus cap/linker-2 hinge contact — a dual defect. |
| | p.Gly208Ala | Core C-terminal | 8.4 | 17.1 | 51.3 | 0.0 | 0 | 0 | 0 | Gly-only φ/ψ in a tight β-sheet; contacts the Asp209 Mg-ligand, propagating to the active site. |
| | p.Asn216Ile | Core C-terminal | 10.5 | 9.9 | 45.2 | 0.0 | 0 | 2 | 0 | Amide H-bonds catalytic-Mg waters (A409 3.4, A411 2.8 Å); Ile removes that coordination. |
| | p.Gly228Cys | Core C-terminal | 14.0 | 23.3 | 57.2 | 0.0 | 0 | 0 | 0 | Gly-only φ/ψ near the structural Mg; Cys cannot adopt it and adds a reactive thiol. |
| | p.Leu243Pro | Core C-terminal | 20.2 | 27.8 | 65.5 | 0.0 | 0 | 0 | 0 | Leu→Pro in a C-terminal α-helix — helix-breaker. |

Distances: sidechain to nearest heavy atom of target (waters retained). Each protomer carries two $Mg^{2+}$ ions: a catalytic $Mg^{2+}$ near the glucose-1,6-bisphosphate (G16BP) pocket (coordinated by Asp12/Asp14/Asp209) and a structural $Mg^{2+}$ in the C-terminal core (coordinated by Phe221/Asp223/Thr226). All intramolecular distances [d($Mg^{2+}$), d(G16BP)] are measured within the G16BP-bound protomer; d($Mg^{2+}$) reports the nearer of the two ions, and d(ChB) is the Cα distance to the partner protomer's catalytic $Mg^{2+}$. ΔSASA: interface burial ($Å^2$). IF Res: partner-chain residues within 4.0 Å. Mg $H_2O$: catalytic $Mg^{2+}$-coordinating waters H-bonding sidechain. HB Part: interchain H-bond candidates (polar atoms $< 3.5$ Å). Human Genome Variation Society (HGVS) protein numbering follows NP_000294.1.

### Supplementary Table 16. Structure-based amenability classification of *PMM2* variants

**Severe-LOF alleles (12) (excluded from amenability stratification):**
p.Gln37Ter ★, p.Arg123Gln, p.Arg141His ★, p.Arg141Cys, p.Asp148Asn ★, p.Phe157Ser ★, p.Pro184Thr, p.Asp188Gly ★, p.Phe207Ser, p.Asp209Gly, p.Thr237Arg ★, c.del(exon 5–8) ★

★ *= variant also observed in the trial cohort (cross-referenced in Supplementary Table 14 and 15); unmarked = literature-only* (Briso-Montiano et al. 2022)*. Confidence: H direct structural/functional evidence; M structural inference.*

#### Likely rescuable (16)

| Variant | Conf | Structural rationale |
| --- | --- | --- |
| p.Thr18Ser | M | Near-isosteric Thr→Ser (OH retained), buried but active-site-adjacent; mildest possible substitution. |
| p.Gln37His | H | Solvent-exposed surface (RSA 86%), chemically mild. |
| p.Lys51Arg | H | Surface basic→basic, charge and geometry preserved (RSA 37%). |
| p.Leu104Val | M | Largest interface burial (82 $Å^2$) but conservative Leu→Val; Ala108Val analog — dimer-weakening is what G16BP stabilization targets. |
| p.Tyr106Phe | M | Aromatic ring preserved; only the peripheral Tyr-OH lost (semi-buried, RSA 24%). |
| p.Ala108Val ★ | H | Interface burial 67 $Å^2$; backbone O→Asn101.ND2 H-bond preserved by any sidechain; Ala→Val small local +CH3. |
| p.Ile120Thr ★ | H | Interface 38 $Å^2$; backbone O→Thr118.N H-bond preserved; new hydroxyl satisfied by solvent. |
| p.Glu139Lys | H | Charge swap on highly exposed cap surface (RSA 78%); no pocket/interface/metal signature. |
| p.Glu151Gly | H | Solvent-exposed (RSA 60%); mild local flexibility change only. |
| p.Arg162Trp | M | Surface-exposed (RSA 56%); aromatic bulk accommodated by solvent. |
| p.Phe183Ser | H | Linker-2 β-strand (flexible tether); literature-responsive partner allele (Iyer et al. 2019). |
| p.Met212Val | H | Conservative aliphatic swap, partially exposed (RSA 47%), remote from catalysis. |
| p.Gly214Arg | M | Maximally exposed loop terminus (RSA >100%); Gly→Arg backbone risk minimal here. |
| p.Gly214Ser | H | Same exposed terminus; small surface change. |
| p.Ala233Thr | H | Mild substitution on exposed surface (RSA 33%). |
| p.Arg239Trp | M | Surface-exposed C-terminus (RSA 56%); no functional-site role. |

#### Borderline (39)

| Variant | Conf | Structural rationale |
| --- | --- | --- |
| p.Pro20Ser | M | Pro→Ser removes backbone rigidity on a loop near the catalytic face (exposed but Pro-constrained). |
| p.Phe31Leu | M | Semi-buried (RSA 18%) aromatic→hydrophobe; modest cavity, repacking-dependent. |
| p.Val43Met | M | Fully buried (RSA 0.4%) conservative bulk increase; mild steric strain. |
| p.Val44Ala | M | Buried Val→Ala; modest core cavity. |
| p.Val44Leu | M | Buried conservative aliphatic bulk increase; accommodatable. |
| p.Gly57Arg | M | Exposed loop (RSA 35%) Gly→Arg; tolerable unless backbone is Gly-specific. |
| p.Val60Leu | M | Fully buried (RSA 0%) conservative hydrophobic bulk increase; threshold packing defect. |
| p.Val67Met | M | Buried Val→Met; preserves hydrophobicity, mild bulk (contrast Val67Gly, NR). |
| p.Tyr76Cys | M | Partially buried (RSA 19%) aromatic-packing loss away from functional sites. |
| p.Gly79Val | M | Exposed (RSA 38%) but restricts Gly backbone freedom. |
| p.Glu93Ala | M | Dimer-interface burial 59 $Å^2$ with interchain H-bonds; Ala non-clashing, dimer-stability defect (rescuable in principle, severity uncertain). |

| Variant | Conf | Structural rationale |
| --- | --- | --- |
| p.Tyr102Cys | M | Partially buried (RSA 25%) cap/interface packing loss. |
| p.Tyr106Cys | M | Partially buried (RSA 24%) aromatic loss; one step worse than Tyr106Phe (rescuable). |
| p.Pro113Leu ★ | M | Interface footprint 18 $Å^2$; Leu112–Pro113 trans (ω 174°), φ/ψ α-helical accessible to all 20. [MAY-018 (Arg141His/Pro113Leu): ΔICARS = -21; MAY-039 (Arg141His/Pro113Leu): ΔICARS = 3] |
| p.Pro113Ser ★ | M | Shares Pro113 geometry; no torsional penalty; loss of interface-loop preorganization. [MAY-040 (Arg141His/Pro113Ser): ΔICARS = -4] |
| p.Pro113Thr ★ | M | Shares Pro113 geometry; no torsional penalty. |
| p.Pro113Ala | M | Same shallow interface; backbone Pro not required, but local rigidity loss keeps it threshold. |
| p.Gly117Cys | M | Interface-edge (20 $Å^2$) Gly→Cys; small enough for local accommodation (contrast Gly117Arg, NR). |
| p.Val129Leu | M | Asn128-adjacent buried cap core; folding-class, no kinetic defect. Fatal in reported compound heterozygotes (Wurm et al. 2007). |
| p.Pro131Ala | M | Buried (RSA 0%) pocket-proximal Pro→Ala; loosens local cap geometry. |
| p.Ile132Thr | M | Mildest of Ile132 trio; Thr occasionally satisfiable buried (contrast Ile132Asn/Phe, NR). Close call. |
| p.Phe144Leu | M | Conservative Phe→Leu (Δvol −23) buried, pocket-proximal (7.7 Å) but not in-pocket. |
| p.Ile153Met | M | Buried conservative aliphatic swap; threshold stability defect. |
| p.Ile153Thr | M | Partial burial (RSA 11%) buried-polar penalty, away from chemistry. |
| p.Asp185Gly ★ | M | Linker-2 turn; flexible, generally tolerable but adds local penalty. [MAY-015 (Asp185Gly/Ile120Thr): ΔICARS = -20] |
| p.Gly186Arg | M | Linker-2 tether (RSA 30%) Gly→Arg; perturbs cap/core hinge, potentially stabilizable. |
| p.His195Arg | M | Semi-buried (RSA 16%) helix terminus; His→Arg bulk perturbs the linker-2 hinge. |
| p.Tyr205Cys | M | Partial burial (RSA 17%) aromatic-packing loss; not at a metal site. |
| p.Phe206Leu | M | Buried conservative Phe→Leu (Δvol −23), analogous to Val231Met/Cys241Ser; Mg 7.6 Å (not ligand). |
| p.Phe207Tyr | M | Conservative buried aromatic→aromatic; buried Tyr-OH desolvation penalty if no partner. |
| p.Asp217Glu | M | Conservative carboxylate swap H-bonding a catalytic-Mg *water* ($2^{nd}$ shell, 3.7 Å); $CH_2$ lengthening risks shell geometry. |
| p.His218Leu | M | Semi-buried (RSA 22%) loss of polarity near (not at) the Mg-support region. |
| p.His218Asp | M | Semi-buried; introduces charge near (not at) the metal-support region. Electrostatic caveat. |
| p.Thr226Ser | M | Structural-Mg neighborhood; conservative (OH retained) but shortened sidechain risks geometry. |
| p.Tyr229Ser | M | Partially exposed (RSA 32%) large truncation; surface mitigates; away from coordination. |
| p.Val231Met ★ | M | Buried C-term core (BSA 0); very high B-factor (dynamic); Val→Met conservative. [MAY-004 (Asp188Gly/Val231Met): ΔICARS = -20; MAY-031 (Arg141His/Val231Met): ΔICARS = -21] |
| p.Thr237Met | M | Buried Thr→Met in C-terminal core; ~48% residual activity, mild in homozygotes (Pérez et al. 2011). |
| p.Arg238Gly | M | C-term core (RSA 16%) truncation; increased backbone flexibility (contrast Arg238Pro, NR). |
| p.Cys241Ser ★ | M | Buried C-term core; isosteric but buried Ser-OH desolvation penalty. |

##### Likely non-rescuable (37)

| Variant | Conf | Structural rationale |
| --- | --- | --- |
| p.Cys9Tyr | H | Fully buried (RSA 0%) major steric bulk near the catalytic loop. |

| Variant | Conf | Structural rationale |
|---|---|---|
| p.Phe11Cys | M | Fully buried large cavity (Δvol −81) immediately N-terminal to catalytic Asp12; active-site geometry risk. |
| p.Gly15Ala ★ | H | β1–α1 catalytic loop (4.4 Å from Mg); loss of Gly flexibility distorts active-site geometry. |
| p.Gly15Arg | H | Same catalytic Gly loop; bulky charge incompatible with required geometry. |
| p.Gly15Glu | H | Same loop; bulky acidic disruption beside the Mg shell. |
| p.Arg21Gly | M | Pocket-proximal basic residue (7.9 Å from G16BP) lost; binding/chemistry defect, not foldable. |
| p.Arg21Trp | H | Same pocket-proximal site; loses the basic residue and adds bulk near the catalytic face. |
| p.Leu32Arg ★ | H | Buried N-term core; charged Arg in hydrophobic pocket → frustration/degradation. |
| p.Gln33Pro ★ | H | Core helix; proline helix-breaker. |
| p.Gly42Arg | H | Fully buried (RSA 0%) Gly→Arg; severe steric/electrostatic frustration. |
| p.Ser47Leu ★ | H | Active-site catalytic loop; loses hydroxyl H-bonding. |
| p.Val52Gly | M | Fully buried Val→Gly; large cavity + backbone entropy in structural core. |
| p.Tyr64Cys | M | Fully buried (RSA 0.9%) aromatic→Cys; large destabilizing cavity. |
| p.Asp65Tyr | M | Semi-buried (RSA 10%) acidic→bulky aromatic; strongly non-conservative. |
| p.Val67Gly | H | Fully buried Val→Gly; cavity + over-flexibility in core. |
| p.Pro69Ser ★ | H | Densely packed core; loses rigidity needed for catalytic packing. |
| p.Asn101Lys | M | Interface H-bond node (4 interchain contacts); Lys breaks the Ala108-stabilizing H-bond and adds charge. |
| p.Cys103Phe | H | Buried (RSA 1.4%) Cys→Phe; large aromatic clash in tight core. |
| p.Gly117Arg | M | Interface (20 $Å^2$) Gly→Arg; bulky charge into a constrained dimer region. |
| p.Phe119Leu ★ | H | Interface (44 $Å^2$); loses inter-subunit aromatic π-stacking, no H-bond compensation. |
| p.Val129Met ★ | M | Buried cap core neighboring G16BP-binding Asn128; destabilizing, $K_m/K_a$ modestly increased (Briso-Montiano et al. 2022; Citro et al. 2018). |
| p.Ile132Phe | M | Buried (RSA 2%) pocket-proximal (7.8 Å); bulky aromatic distorts cap packing near the pocket. |
| p.Ile132Asn | M | Same buried pocket-proximal site; buried unsatisfied amide. |
| p.Phe172Val | M | Fully buried Phe→Val large cavity (Δvol −50); severe destabilizer, no rescuable native state. |
| p.Gly175Arg | H | 4.0 Å from G16BP; Arg invades the substrate pocket and disrupts cap closure. |
| p.Gly176Val | H | 3.4 Å from G16BP; even Val occludes the substrate pocket. |
| p.Gln177His ★ | H | G16BP-pocket-adjacent (4.0 Å) + cap/linker-2 hinge; dual defect. |
| p.Cys192Gly | H | Buried (RSA 0%) linker helix; cavity + backbone entropy → hinge destabilization. |
| p.Phe206Ser | H | Fully buried Phe→Ser near the Mg-support core; large cavity + buried-polar desolvation. |
| p.Gly208Ala ★ | H | Catalytic; ~6 Å from Mg, contacts Asp209 Mg-ligand; Gly-only φ/ψ. |
| p.Asn216Ile ★ | H | C-term core; amide H-bonds catalytic-Mg waters (A409 3.4, A411 2.8 Å); Ile removes that capacity. |
| p.Asp223Asn | H | Structural-Mg ligand (Phe221/Asp223/Thr226); Asn removes the coordinating carboxylate. |
| p.Asp223Glu | M | Same metal ligand; Asp→Glu lengthens the carboxylate, distorting octahedral Mg geometry (contrast Asp217Glu, 2nd-shell). |
| p.Gly228Cys ★ | H | C-term β-strand near structural Mg; Gly-only φ/ψ inaccessible to Cys. |
| p.Gly228Arg | H | Same Gly-constrained strand; Arg adds bulk + charge atop the backbone strain. |

| Variant | Conf | Structural rationale |
|:---:|:---:|---|
| p.Arg238Pro | H | C-term helical segment; proline backbone-breaker (cf. Leu243Pro). |
| p.Leu243Pro ★ | H | C-term α-helix; Leu→Pro helix-breaker. |

Human Genome Variation Society (HGVS) protein numbering follows NP_000294.1. c.del(exon 5–8) indicates the multiexon deletion: exons 5 through 8 [NC_000016.9:g.(8900265_8904935)_(8943195_?)del].
